# HIV control in an era of severe resource constraints: a multi-model analysis of the minimum package needed to sustain HIV incidence reductions across epidemiological settings in sub-Saharan Africa

**DOI:** 10.64898/2026.12.08.26369934

**Authors:** Meghan Reidy, Maria Nadia Carvalho, Robert Glaubius, Rachel Esra, Rowan Martin-Hughes, Anna L Bowring, Debra ten Brink, Daniel T Citron, Anna Bershteyn, Mmatlou Kubyana, Jennifer Smith, Loveleen Bansi-Matharu, Tara D Mangal, Michael Pickles, Paul Revill, Andrew N Phillips, Dobromir Dimitrov, Edinah Mudimu, Katharine Kripke

## Abstract

**Background:** Recent shifts in the HIV funding landscape and uncertainty around the future availability of HIV resources make it important to identify a minimum package of services that can be implemented to maintain HIV incidence decline and reduce program costs. Although primary prevention services may not always be as cost-effective as antiretroviral therapy (ART), they can complement treatment in sustaining epidemic control, and in some settings, may be cost-saving. This multi-model exercise identifies minimum packages of interventions likely to reduce HIV incidence by at least 10% over the next 50 years across different epidemic settings in sub-Saharan Africa.

**Methods and Findings:** Six well-established HIV epidemic models were used to identify the components of minimum HIV intervention packages necessary to reduce incidence in eight countries and one subnational region in sub-Saharan Africa. A “base” comparator scenario was developed where HIV prevention, treatment adherence support, and some HIV testing programs were discontinued, while treatment availability was maintained. Parameters were adjusted to align resulting testing and treatment cascades between models. A “minimum package” scenario was identified for each setting by adding back interventions in order of cost-effectiveness, starting with the one with the smallest incremental cost-effectiveness ratio relative to the base scenario, until a 10% or more HIV incidence decline over 50 years (2024 to 2073) was achieved. Interventions that reduced overall HIV costs while averting Disability-Adjusted Life Years (DALYs) were also included in this minimum package. For context, we included a “status quo” scenario in which interventions continued as they were in 2024, before significant reductions in HIV funding occurred, and a “worst-case” scenario in which, in addition to the cuts in the base scenario, ART coverage was reduced by 50%.

Models generally agreed that at least some primary HIV prevention interventions were required to ensure declining HIV incidence below 2023 levels or reduced program costs. The number of interventions identified in the minimum package increased with a country’s adult HIV incidence in 2023. In countries with lower HIV incidence, some primary HIV prevention interventions remained essential for achieving declining incidence or were projected to be cost-saving. In countries with higher HIV incidence, most of the interventions were required in at least one model to reduce HIV incidence, suggesting that maintaining the 2024 programs coverage is necessary to ensure that HIV incidence continues to decline. In nearly every modelled setting, the worst-case scenario predicts rapid rises in HIV incidence.

**Conclusions:** This exercise establishes that prevention interventions are necessary for incidence to decline, and that some primary prevention interventions are still necessary in lower incidence countries for HIV incidence to decline. Universal access to ART is also a critical intervention, and countries should continue to prioritize treatment goals. In addition, the use of multiple independent models can inform policy decisions by validating key findings and providing robust evidence across diverse assumptions and settings.

**Authors summary:** *Why was this study done?:*

- This multi-model exercise was conducted to identify strategies for long-term epidemiological control of HIV in different epidemic settings in sub-Saharan Africa. In particular, the exercise sought to identify the essential elements of HIV programs necessary to maintain incidence decline.
- The main research questions were: (1) are there settings in which HIV incidence continues to decline even if proactive HIV testing and primary prevention are discontinued, and (2) in settings where HIV incidence does not decline, what is required to control HIV? In this study, we defined HIV control as reducing HIV incidence by at least 10% over the time period studied, 2024–2073. We also asked what would happen to HIV incidence if treatment coverage were not maintained.

*What did the researchers do and find?:*

- Six well-established HIV models were used in nine settings, with four scenarios modeled: a “base” scenario in which primary HIV prevention programs, ART adherence support, and some HIV testing were all discontinued while ART provision was kept in place; a “minimum package” scenario of interventions needed to ensure HIV incidence decline; a “status quo” scenario in which interventions continue as they were in 2024, before significant reductions in HIV funding occurred; and a “worst-case” scenario with a 50% reduction in ART coverage.
- In four of the eight countries assessed, some of the models projected HIV incidence declining in the base scenario.
- Minimum packages of interventions for HIV epidemic control, defined as a 10% incidence reduction from 2024 to 2073, were identified for all countries.
- HIV incidence increased dramatically in the worst-case scenarios in all countries except Malawi, where one model predicted a decrease, and Côte d’Ivoire where two of three models projected a decrease in incidence.

*What do these findings mean?:*

- In most settings, primary HIV prevention interventions remain necessary to avoid increases in incidence, and in many settings, may be cost-saving. Higher incidence settings require more primary prevention interventions to reduce HIV incidence below 2023 levels.
- It is essential that ART programs be maintained not only to avoid morbidity and mortality, but also to ensure that HIV incidence does not increase; reductions in treatment lead to increasing HIV incidence and mortality.

## Introduction

For over a decade, global HIV programs have focused primarily on achievement of treatment cascade targets. This began in 2014 when UNAIDS set the 90-90-90 targets to diagnose 90% of all HIV-positive persons, provide antiretroviral therapy (ART) for 90% of those diagnosed, and achieve viral suppression for 90% of those treated by 2020 [1,2]. These treatment cascade targets were later extended to 95-95-95 in order to reach the goal of ending AIDS as a public health threat by 2030 [3]. Substantial progress towards these targets has been made in many African countries, with Eastern and Southern Africa having reached 93-91-95 in 2024, and 56% fewer new HIV infections estimated in sub-Saharan Africa than in 2010 [4].

As treatment has scaled up, HIV incidence has declined, raising the question of whether primary prevention programs, defined as interventions whose main purpose is preventing HIV transmission, are still needed to support declining HIV incidence, and how that might vary by epidemic context. Cost-effectiveness analyses, based on mathematical modeling, have influenced policy and funding decisions and have been a primary criterion in evaluating the introduction, prioritization, expansion, and continuation of HIV prevention interventions such as voluntary medical male circumcision (VMMC) and oral pre-exposure prophylaxis (PrEP), and in supporting development of a potential HIV vaccine and other HIV prevention interventions [5–12]. Several modeling analyses have demonstrated that as HIV incidence in a population decreases, primary HIV prevention becomes less cost-effective, since fewer HIV acquisitions are prevented per person using prevention [13,14]. This has made it increasingly challenging to justify sustained funding for primary prevention interventions. However, whether an intervention meets specified criteria for cost-effectiveness, and whether it is necessary to achieve or sustain HIV incidence reductions, are different questions. Here we focus primarily on the latter question.

The need to prioritize essential elements of the HIV response has become increasingly urgent as shifts in the HIV funding landscape have led to funding shortfalls and greater uncertainty regarding future availability of resources. Against the backdrop of the evolving funding landscape, it is important to identify minimum packages of interventions, tailored to countries’ diverse epidemics, sufficient to support long-term declines in HIV incidence and thereby avoid epidemic resurgence. This multi-model exercise aimed to identify the essential components of HIV service packages needed for HIV incidence to decline across diverse epidemic settings in sub-Saharan Africa.

## Methods

### Study design

A coordinated, multi-model exercise involving multiple independent modeling teams was conducted to identify essential components of minimum service packages for long-term HIV epidemic control, which we defined for this exercise as HIV incidence in 2073 at least 10% lower than in 2023. The information provided here follows the Guidelines for Accurate and Transparent Health Estimates Reporting (GATHER) as documented in *S 1. GATHER checklist*.

The exercise focused on eight sub-Saharan African countries: Cote d’Ivoire, Eswatini, Kenya, Malawi, Mozambique, South Africa, Uganda, and Zimbabwe, as well as the former Nyanza province in Kenya, to represent the heterogeneity of the epidemic sub-nationally. The settings were selected based on a requirement that at least two participating modeling groups were able to analyze each within time constraints of the project. Prior to embarking on the exercise, we assessed the set of countries to ensure that there was variation in the epidemic characteristics represented, using a classification system we derived subjectively, categorizing the countries by HIV incidence and progress towards the ART cascade targets. All countries included in the modeling study have generalized HIV epidemics with HIV incidence and progress towards the ART targets listed in Table **1**.

**Table 1.**
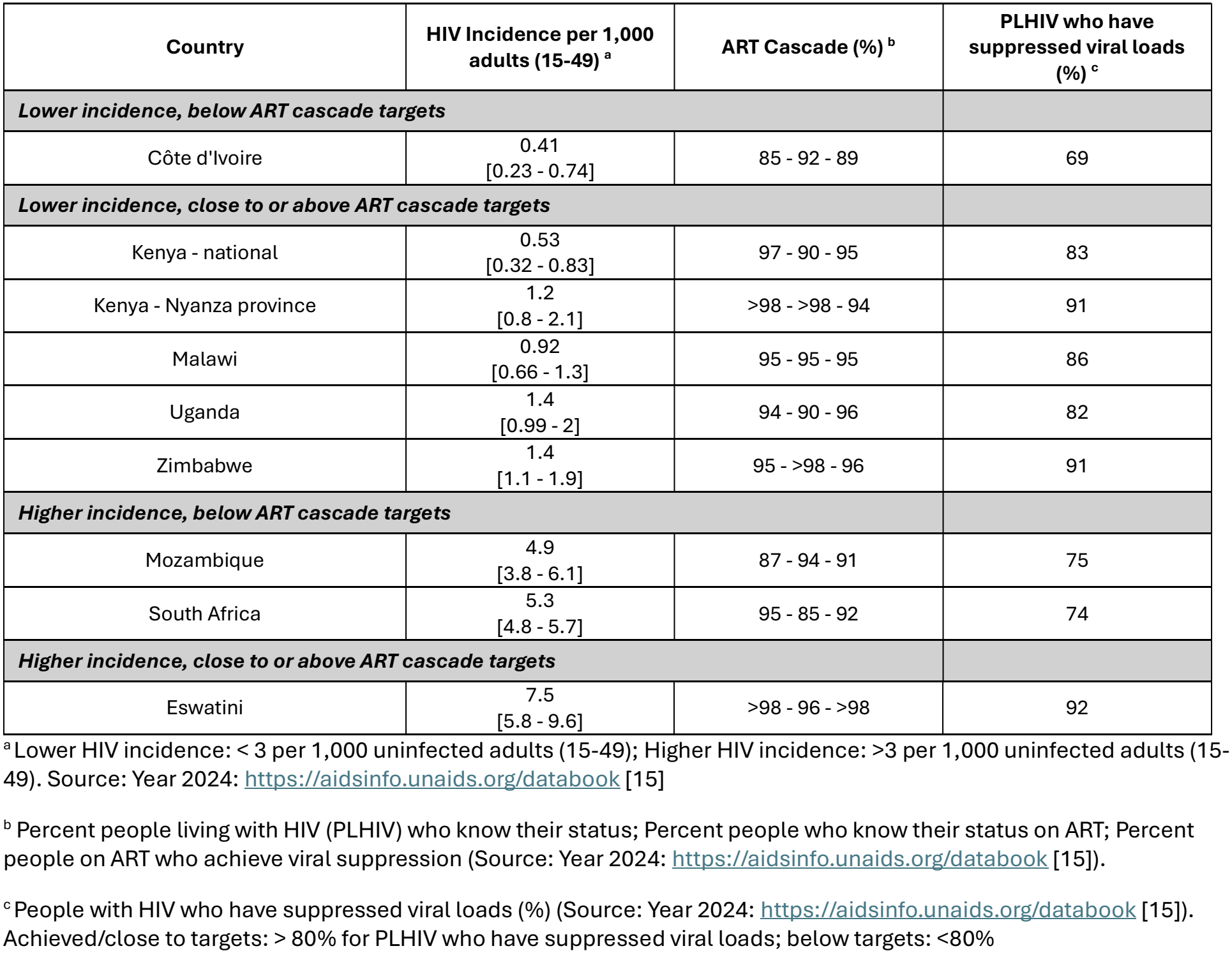
Modeled countries by classification, 2023.

| **Country** | **HIV Incidence per 1,000 adults (15-49)<sup>a</sup>** | **ART Cascade (%)<sup>b</sup>** | **PLHIV who have suppressed viral loads (%)<sup>c</sup>** |
|---|---|---|---|
| ***Lower incidence, below ART cascade targets*** |  |  |  |
| Côte d'Ivoire | 0.41<br>[0.23 - 0.74] | 85 - 92 - 89 | 69 |
| ***Lower incidence, close to or above ART cascade targets*** |  |  |  |
| Kenya - national | 0.53<br>[0.32 - 0.83] | 97 - 90 - 95 | 83 |
| Kenya - Nyanza province | 1.2<br>[0.8 - 2.1] | >98 - >98 - 94 | 91 |
| Malawi | 0.92<br>[0.66 - 1.3] | 95 - 95 - 95 | 86 |
| Uganda | 1.4<br>[0.99 - 2] | 94 - 90 - 96 | 82 |
| Zimbabwe | 1.4<br>[1.1 - 1.9] | 95 - >98 - 96 | 91 |
| ***Higher incidence, below ART cascade targets*** |  |  |  |
| Mozambique | 4.9<br>[3.8 - 6.1] | 87 - 94 - 91 | 75 |
| South Africa | 5.3<br>[4.8 - 5.7] | 95 - 85 - 92 | 74 |
| ***Higher incidence, close to or above ART cascade targets*** |  |  |  |
| Eswatini | 7.5<br>[5.8 - 9.6] | >98 - 96 - >98 | 92 |

<sup>a</sup> Lower HIV incidence: < 3 per 1,000 uninfected adults (15-49); Higher HIV incidence: >3 per 1,000 uninfected adults (15-49). Source: Year 2024: https://aidsinfo.unaids.org/databook [15]
<sup>b</sup> Percent people living with HIV (PLHIV) who know their status; Percent people who know their status on ART; Percent people on ART who achieve viral suppression (Source: Year 2024: https://aidsinfo.unaids.org/databook [15]).
<sup>c</sup> People with HIV who have suppressed viral loads (%) (Source: Year 2024: https://aidsinfo.unaids.org/databook [15]). Achieved/close to targets: > 80% for PLHIV who have suppressed viral loads; below targets: <80%

No ethics approval was sought for this mathematical modeling study which did not involve any human subjects and used only publicly available data and data that have been previously published.

### Models included

Six well-established HIV models contributed to the modeling study; however, not all models were applied in each of the nine settings. The use of multiple models for each country helped contextualize uncertainty and uncover key insights from the exercise. Included models with short description and settings in which they are applied are listed in Table 2. Each model has been described in detail elsewhere, and a summary of each model is available on the HIV Modelling Consortium website^1^, with additional details provided in *S 2-S 7*.

**Table 2.** Description of model characteristics and where each model was implemented.

|  | **Institution** | **Model type** | **Interventions included** | **Côte d’Ivoire** | **Kenya - national** | **Uganda** | **Malawi** | **Zimbabwe** | **Kenya - Nyanza** | **Mozambique** | **Eswatini** | **South Africa** |
|---|---|---|---|---|---|---|---|---|---|---|---|---|
| **Goals** [16] | Avenir Health | Deterministic compartmental HIV epidemic simulation model | HIV testing (modeled indirectly), ART, PrEP, VMMC, Condom promotion and/or availability, Key population outreach (MSM, FSW, PWID) | X | X | X | X | X | X | X | X | X |
| **Optima HIV** [17] | Burnet Institute | Deterministic compartmental HIV epidemic simulation model | HIV testing (including self-testing), ART (including adherence), PMTCT, PrEP, VMMC, condom promotion and/or availability, country-specified population outreach (including FSW, MSM, TGW, PWID, prisoners, AGYW, ABYM) | X | X | X | X | X |  | X | X | X |
| **EMOD HIV**[18] | New York University, University of South Africa, Institute for Disease Modeling | Agent-based stochastic simulation model | HIV testing (including self-testing), ART, PrEP, VMMC |  |  |  | X | X | X |  |  | X |
| **HIV Synthesis** [19] | University College London | Agent-based stochastic simulation model | HIV testing (including self-testing), ART (including adherence), PMTCT, PrEP, VMMC, condom promotion and/or availability, key population outreach (MSM, FSW) | X |  |  | X | X |  |  |  |  |
| **PopART-IBM** [20] | Imperial College London, Fred Hutchinson Cancer Center | Agent-based stochastic simulation model | HIV testing, ART, PrEP, VMMC, Condom use |  |  |  |  | X |  |  |  |  |
| **Thanzi la Onse** [21] | Imperial College and University of York | Agent-based stochastic simulation model | HIV testing (including self-testing), ART (including adherence), PMTCT, PrEP, VMMC, key population outreach (FSW) |  |  |  | X |  |  |  |  |  |

Note: countries are arranged from lower to higher HIV incidence starting from the left. ART: antiretroviral treatment; PrEP: pre-exposure prophylaxis; VMMC: voluntary medical male circumcision; MSM: men who have sex with men; FSW: female sex workers; PWID: people who inject drugs; PMTCT: prevention of mother-to-child transmission; TGW: transgender women; AGYW: adolescent girls and young women; ABYM: adolescent boys and young men.

### Scenarios

The exercise explores four scenarios over a 50-year time horizon: status quo, base, worst-case, and a minimum package of interventions needed for long-term HIV control. The minimum package scenario was identified by the analysis for each model/country combination.

#### Status Quo

The status quo scenario serves as a reference, assuming that HIV programs continue as represented in their model in 2024 without changes for 50 years into the future.

#### Base

For each country, the set of models being used were aligned around a base scenario, modified from each model’s status quo scenario in 2024. This base scenario assumes discontinuation of all HIV prevention programs as well as ART adherence support and some decreases in HIV testing, while keeping ART availability in place. Due to differences in the models’ ability to explicitly represent testing and adherence interventions, models aligned to the post-2023 ART cascade trends generated by the Optima HIV model for each country. For the post-2023 period, Optima HIV assumed a 50% reduction in facility-based HIV testing, cessation of all other testing modalities, and maintenance of ART coverage among the existing treatment population, with no additional ART adherence support or viral load testing.

#### Worst

The “worst-case” scenario assumes a severe decrease in ART availability, modeled as 50% reduction in ART coverage relative to the base scenario, starting in 2024. This reduction applies to all ART services, including prevention of mother-to-child transmission (PMTCT) and pediatric ART.

#### Minimum package for control

Starting from the base scenario, a “minimum package” was identified by adding back interventions according to their ranking by cost per disability-adjusted life year (DALY) averted until HIV incidence in 2073 was 10% below its 2023 level. The list of interventions assessed included: PrEP (separately for MSM, FSW, and AGYW and pregnant women in high incidence settings), VMMC, condoms, key population outreach (FSW and MSM), proactive HIV testing, and adherence support. Descriptions of how these interventions were implemented in each model can be found in *S 8*. The interventions were first assessed individually by adding them one at a time to the base scenario, using standardized scale-up targets (Table 3). The costs and DALYs averted, each discounted using a 3% rate, were used to calculate the incremental cost-effectiveness ratio (ICER) of adding each intervention relative to the base scenario. Then, following the rank order from smallest to largest ICER, interventions were added to the base scenario until incidence in 2073 was at least 10% lower than in 2023. The 10% decline threshold was used to account for stochastic variation in the simulation models and other sources of uncertainty. Any remaining interventions that were cost-saving (i.e., that reduced total spending and averted DALYs relative to the base scenario), even if they were not required for HIV incidence decline, were also included in the minimum package.

**Table 3.** Modeled interventions and scale-up targets.

| **Intervention** | **Scaleup targets** |
|---|---|
| Pre-exposure prophylaxis (PrEP) | Key Populations: 25% coverage for oral only, 50% for choice of oral or injectable<br>AGYW / pregnant women in high incidence settings: 10% for oral only, 30% for choice of oral or injectable |
| Voluntary male medical circumcision (VMMC) | Continue trends based on 2015 – 2020 until 90% coverage among 15-24 is achieved, then maintain coverage |
| Condoms | status quo 2024 |
| Key population outreach | status quo 2024 |
| HIV testing | status quo 2024 |
| Adherence support | status quo 2024 |

AGYW: adolescent girls and young women

### Analysis

Each modeling group identified minimum packages for each setting they modeled, resulting in multiple potential minimum packages per setting. Since not all models represented all interventions, and the number of models varied by setting, a scoring system was developed to summarize the results and compare minimum packages across models and settings. For each intervention in each country, we defined a “necessity score” as the ratio of the number of models including that intervention in the minimum package in that country, to the number of models that simulated that intervention in that country. Ranging from 0 to 1, a higher score implies that there is more consensus across models that the intervention is needed for HIV control in that country. The score makes it possible to rank minimum package interventions for each country and across countries and to look for trends in numbers of interventions needed in the minimum packages across countries.

## Results

### Incidence trends in the base, status quo, and worst-case scenarios

Differences in 2023 HIV incidence by country across models are presented in Fig 1. In the base scenario, which assumed the discontinuation of proactive HIV testing and primary prevention programs, projections of HIV incidence varied across models and settings (Table 4). In most lower-incidence countries, several models projected continued declines in HIV incidence, although results were not always consistent across models within the same country. In Côte d’Ivoire, the former Nyanza Province of Kenya, and Zimbabwe, most models projected declining incidence under the base scenario, however, the HIV Synthesis model projected increases in Côte d’Ivoire and Zimbabwe. In all countries where it was applied, the HIV Synthesis model projected increasing HIV incidence in the base scenario (Côte d’Ivoire, Malawi, and Zimbabwe). Model projections at the national level for Kenya, and for Malawi, were mixed, with some models indicating increasing incidence and others suggesting continued declines. In Uganda, both models projected increasing HIV incidence under the base scenario. In contrast, for all higher-incidence settings, models consistently projected increases in HIV incidence in the absence of proactive HIV testing and primary prevention interventions.

**Table 4.** Modeled HIV incidence among adults 15-49 in 2023 and 2073 with percent change.

| **Country** | **Scenario** | **HIV incidence per 1,000 uninfected (15-49), 2023 (undiscounted)** |  |  |  |  |  | **HIV incidence per 1,000 uninfected (15-49), 2073 (undiscounted)** |  |  |  |  |  | **HIV incidence (15-49), % change (undiscounted)** |  |  |  |  |  |
|  |  | **EMOD** | **Goals** | **HIV Synthesis** | **Optima HIV** | **Thanzi** | **PopART** | **EMOD** | **Goals** | **HIV Synthesis** | **Optima HIV** | **Thanzi** | **PopART** | **EMOD** | **Goals** | **HIV Synthesis** | **Optima HIV** | **Thanzi** | **PopART** |
|---|---|---|---|---|---|---|---|---|---|---|---|---|---|---|---|---|---|---|---|
| Cote d'Ivoire | Base |  | 0.4 | 0.6 | 0.5 |  |  |  | 0.0 | 2.8 | 0.1 |  |  |  | -95% | 399% | -83% |  |  |
|  | Worst |  | 0.4 | 0.6 | 0.5 |  |  |  | 0.0 | 4.8 | 0.4 |  |  |  | -90% | 764% | -19% |  |  |
|  | SQ |  | 0.4 | 0.6 | 0.5 |  |  |  | 0.0 | 0.2 | 0.0 |  |  |  | -98% | -65% | -93% |  |  |
|  | Package |  | 0.4 | 0.6 | 0.5 |  |  |  | 0.0 | 0.4 | 0.1 |  |  |  | -96% | -26% | -83% |  |  |
| Kenya - national | Base |  | 0.4 |  | 1.2 |  |  |  | 0.3 |  | 1.7 |  |  |  | -37% |  | 41% |  |  |
|  | Worst |  | 0.4 |  | 1.2 |  |  |  | 1.2 |  | 5.9 |  |  |  | 167% |  | 385% |  |  |
|  | SQ |  | 0.4 |  | 1.2 |  |  |  | 0.0 |  | 0.8 |  |  |  | -94% |  | -34% |  |  |
|  | Package |  | 0.4 |  | 1.2 |  |  |  | 0.2 |  | 0.9 |  |  |  | -54% |  | -28% |  |  |
| Uganda | Base |  | 1.4 |  | 1.1 |  |  |  | 4.9 |  | 1.3 |  |  |  | 257% |  | 14% |  |  |
|  | Worst |  | 1.4 |  | 1.1 |  |  |  | 9.7 |  | 9.4 |  |  |  | 603% |  | 725% |  |  |
|  | SQ |  | 1.4 |  | 1.1 |  |  |  | 0.2 |  | 0.2 |  |  |  | -84% |  | -82% |  |  |
|  | Package |  | 1.4 |  | 1.1 |  |  |  | 0.3 |  | 0.5 |  |  |  | -80% |  | -55% |  |  |
| Malawi | Base | 3.1 | 0.9 | 2.5 | 1.5 | 1.5 |  | 1.0 | 5.8 | 6.0 | 2.5 | 0.7 |  | -69% | 574% | 137% | 63% | -54% |  |
|  | Worst | 3.1 | 0.9 | 2.4 | 1.5 | 1.6 |  | 9.3 | 12.7 | 11.7 | 20.9 | 1.5 |  | 204% | 1367% | 385% | 1280% | -3% |  |
|  | SQ | 3.1 | 0.9 | 2.5 | 1.5 | 1.5 |  | 0.6 | 0.0 | 1.5 | 0.3 | 0.1 |  | -80% | -98% | -40% | -82% | -92% |  |
|  | Package |  | 0.9 | 2.5 | 1.5 |  |  |  | 0.4 | 1.5 | 0.6 |  |  |  | -58% | -42% | -61% |  |  |
| Zimbabwe | Base | 2.5 | 0.7 | 4.3 | 0.9 |  | 1.5 | 1.4 | 0.1 | 7.6 | 0.7 |  | 1.3 | -44% | -78% | 78% | -28% |  | -16% |
|  | Worst | 2.6 | 0.7 | 3.7 | 0.9 |  | 2.3 | 13.3 | 5.1 | 11.6 | 15.9 |  | 8.2 | 422% | 643% | 214% | 1594% |  | 251% |
|  | SQ | 2.5 | 0.7 | 4.3 | 0.9 |  | 1.3 | 0.2 | 0.0 | 2.9 | 0.1 |  | 0.1 | -93% | -99% | -32% | -90% |  | -94% |
|  | Package |  | 0.7 | 3.9 |  |  | 1.3 |  | 0.1 | 2.9 |  |  | 0.1 |  | -87% | -27% |  |  | -89% |
| Kenya - Nyanza | Base | 4.0 | 2.1 |  |  |  |  | 2.3 | 1.2 |  |  |  |  | -43% | -43% |  |  |  |  |
|  | Worst | 4.0 | 2.1 |  |  |  |  | 11.9 | 6.7 |  |  |  |  | 199% | 220% |  |  |  |  |
|  | SQ | 4.0 | 2.1 |  |  |  |  | 0.2 | 0.2 |  |  |  |  | -95% | -91% |  |  |  |  |
|  | Package | 4.0 | 2.1 |  |  |  |  | 0.5 | 0.4 |  |  |  |  | -87% | -82% |  |  |  |  |
| Mozambique | Base |  | 4.2 |  | 5.9 |  |  |  | 7.0 |  | 11.8 |  |  |  | 66% |  | 100% |  |  |
|  | Worst |  | 4.2 |  | 5.9 |  |  |  | 25.2 |  | 49.1 |  |  |  | 492% |  | 731% |  |  |
|  | SQ |  | 4.2 |  | 5.9 |  |  |  | 0.5 |  | 1.2 |  |  |  | -87% |  | -79% |  |  |
|  | Package |  | 4.2 |  | 5.9 |  |  |  | 2.4 |  | 4.6 |  |  |  | -43% |  | -21% |  |  |
| Eswatini | Base |  | 5.7 |  | 5.7 |  |  |  | 15.3 |  | 31.0 |  |  |  | 168% |  | 443% |  |  |
|  | Worst |  | 5.7 |  | 5.7 |  |  |  | 36.9 |  | 98.5 |  |  |  | 545% |  | 1627% |  |  |
|  | SQ |  | 5.7 |  | 5.6 |  |  |  | 2.1 |  | 1.9 |  |  |  | -63% |  | -66% |  |  |
|  | Package |  | 5.7 |  | 5.6 |  |  |  | 0.4 |  | 4.0 |  |  |  | -93% |  | -28% |  |  |
| South Africa | Base | 7.4 | 6.3 |  | 5.0 |  |  | 7.9 | 26.2 |  | 13.2 |  |  | 7% | 314% |  | 166% |  |  |
|  | Worst | 7.4 | 6.3 |  | 5.0 |  |  | 23.9 | 45.3 |  | 39.9 |  |  | 222% | 615% |  | 701% |  |  |
|  | SQ | 7.2 | 6.3 |  | 4.6 |  |  | 2.4 | 4.6 |  | 3.7 |  |  | -66% | -27% |  | -19% |  |  |
|  | Package | 7.4 | 6.3 |  | 4.6 |  |  | 3.9 | 4.4 |  | 3.7 |  |  | -48% | -31% |  | -20% |  |  |

In the status quo scenario, in which intervention coverage from 2024 was maintained in the future, all models in all countries projected HIV incidence declines. In the worst-case scenario, in which ART coverage was reduced by 50%, with the exception of Malawi and Côte d’Ivoire, all models projected HIV incidence to increase in all settings. In Côte d’Ivoire, two out of three models predicted a decrease, and in Malawi, one model predicted a decrease. Modeled projections of trends in HIV incidence in each country for each scenario are presented in Fig 2. HIV incidence results by scenario, model, and year are given in *S 10. HIV incidence (15-49 years) results by scenario, model, and year*.

**Fig 1.**
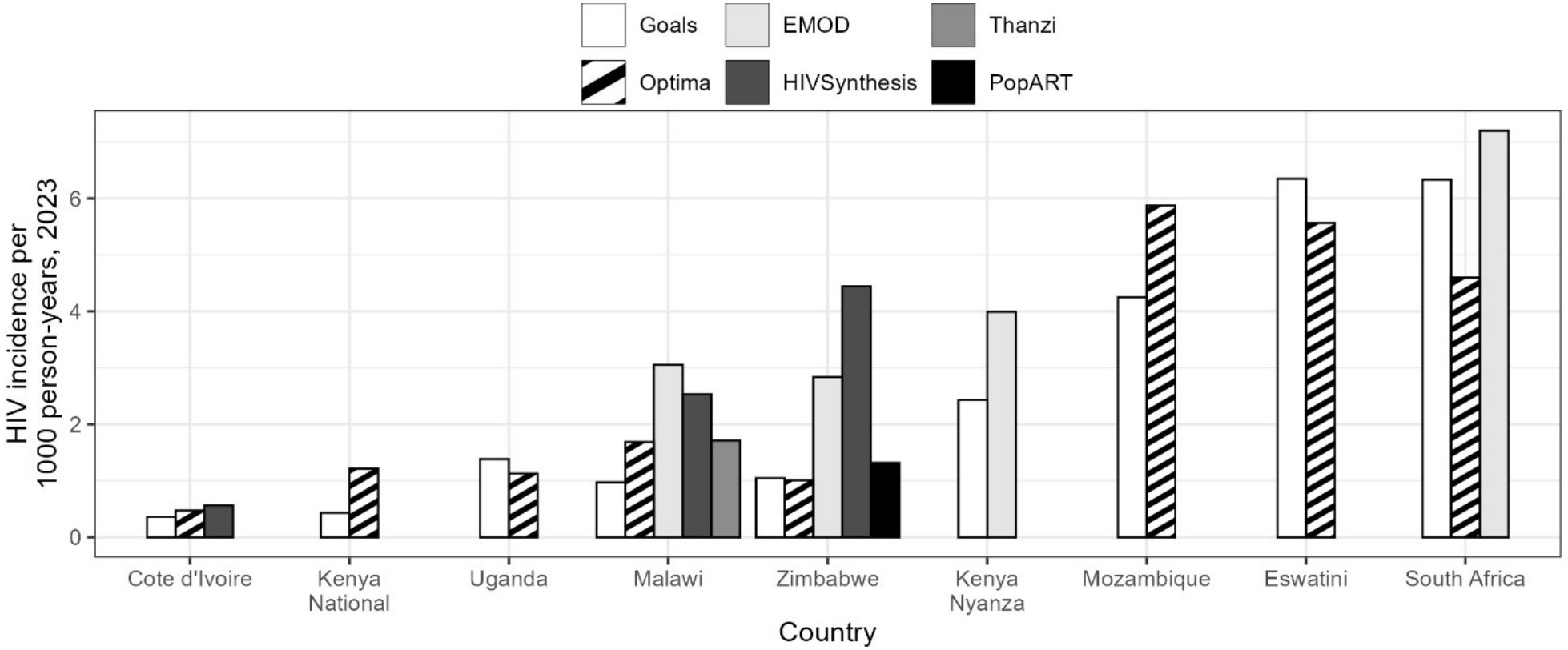
HIV incidence per 100 person-years in 2023 by country and model.

**Fig 2.**
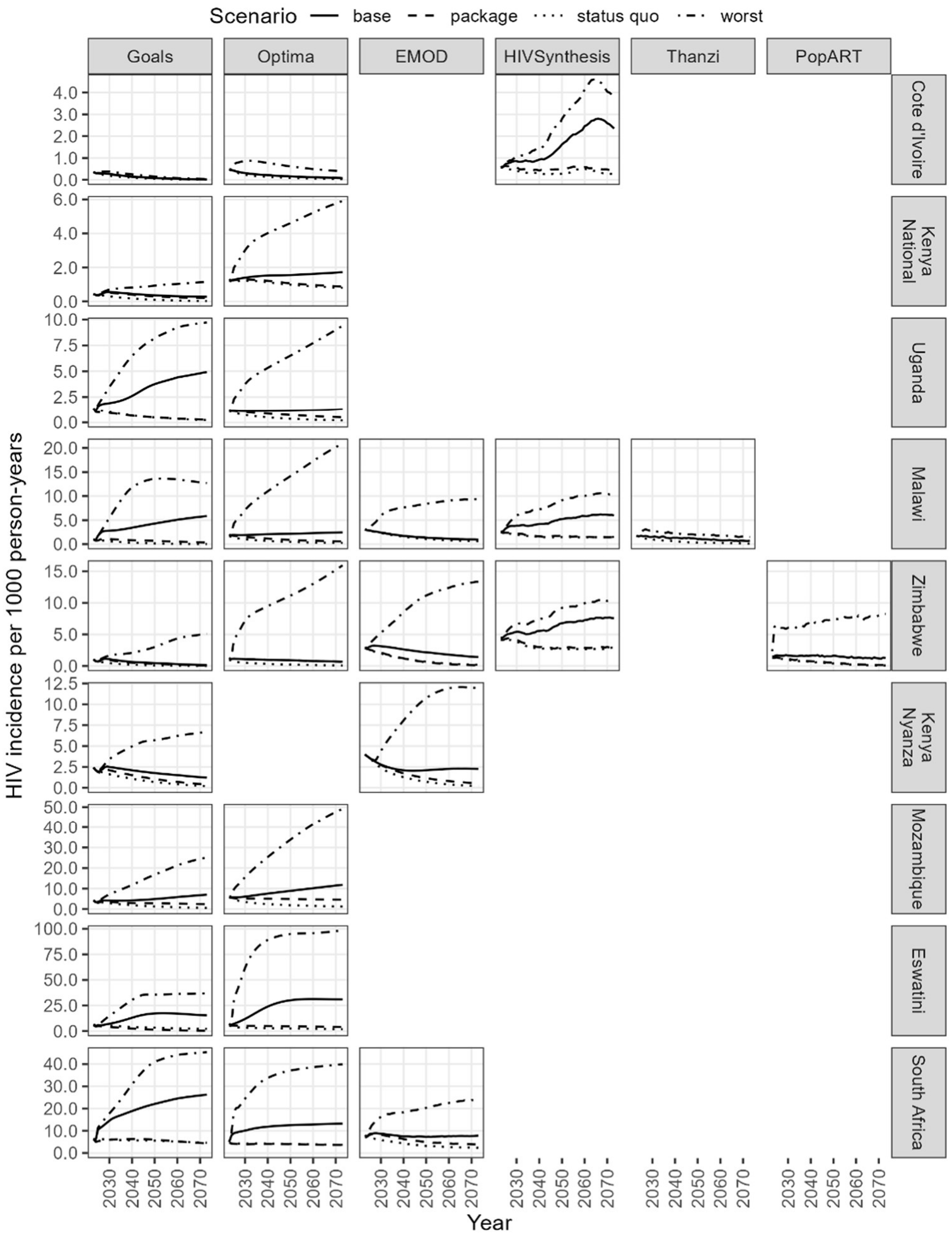
HIV incidence by scenario and model.

### Minimum packages of services required to achieve declining HIV incidence

Fig 3 shows the minimum package identified by each model for each country, with countries ordered from left to right according to increasing adult (15-49) HIV incidence in 2023. For settings where a model projected declining incidence in the base scenario, the minimum package included only those interventions which were cost-saving relative to the base. This was the case for Cote d’Ivoire (Goals), Kenya national (Goals), Kenya Nyanza province (EMOD, Goals), and Zimbabwe (Goals, PopART-IBM). If no interventions were cost-saving, the minimum package was empty. This was the case in Cote d’Ivoire (Optima HIV), Malawi (EMOD, Thanzi la Onse), and Zimbabwe (EMOD, Optima HIV).

**Fig 3.**
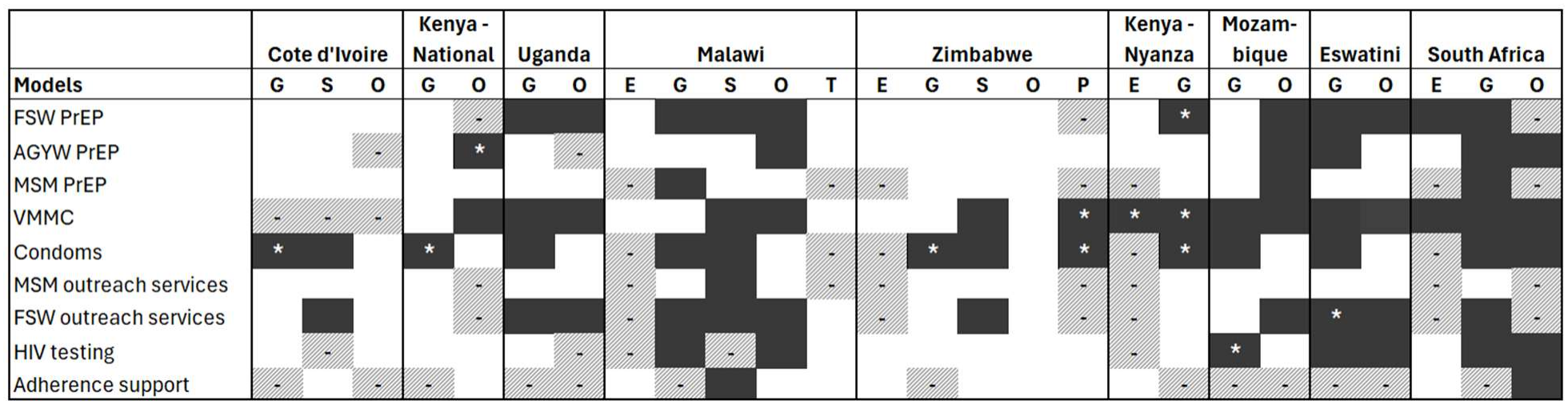
Minimum package interventions by country and model. The “Models” row reports which models participated in each location. Model abbreviations: E (EMOD HIV); G (Goals); S (HIV Synthesis); O (Optima HIV); P (PopART-IBM); T (Thanzi la Onse). Intervention rows indicate which models included the intervention in their minimum package for each country. A dark box indicates interventions included in the minimum package. An “*” in the dark box indicates interventions that were cost-saving but not necessary for incidence decline. Grey boxes with “-” indicate interventions that were not evaluated in a given model.

Because of the high level of variation in minimum packages across models within each country, we examined the necessity score of each intervention in each country to assess its importance for sustained future HIV control. This approach allowed us to identify trends both within and across countries. Since models implemented costs for oral and method mix PrEP differently, we present PrEP by client population rather than by PrEP modality to improve interpretability. Analysis of necessity scores revealed clear trends across the initial country classifications based on HIV incidence. In contrast, we observed no consistent patterns related to countries’ progress toward achieving ART cascade targets. Table 5 shows the scores of the minimum package interventions in lower incidence countries (in increasing order of adult incidence from left to right); the sum (total score) across interventions indicates how many of the prevention interventions are needed for sustained HIV control. It generally shows an increase in the number of interventions needed from left to right, except in Zimbabwe, where a greater proportion of the models showed HIV incidence decreasing in the base scenario. The sum of the scores for each intervention across countries enabled us to rank interventions based on how frequently they appeared in the minimum packages in these lower incidence countries, with condoms and VMMC leading in ranking.

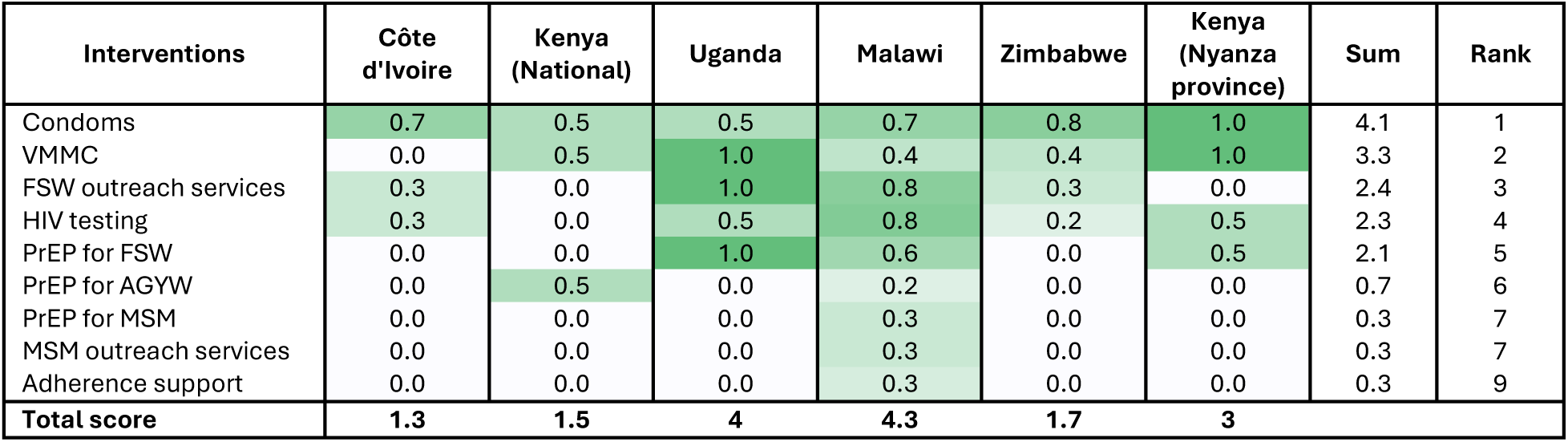

**Table 5.** Score of number of interventions in minimum package among lower HIV incidence countries.

| **Interventions** | **Côte d'Ivoire** | **Kenya (National)** | **Uganda** | **Malawi** | **Zimbabwe** | **Kenya (Nyanza province)** | **Sum** | **Rank** |
|---|---|---|---|---|---|---|---|---|
| Condoms | 0.7 | 0.5 | 0.5 | 0.7 | 0.8 | 1.0 | 4.1 | 1 |
| VMMC | 0.0 | 0.5 | 1.0 | 0.4 | 0.4 | 1.0 | 3.3 | 2 |
| FSW outreach services | 0.3 | 0.0 | 1.0 | 0.8 | 0.3 | 0.0 | 2.4 | 3 |
| HIV testing | 0.3 | 0.0 | 0.5 | 0.8 | 0.2 | 0.5 | 2.3 | 4 |
| PrEP for FSW | 0.0 | 0.0 | 1.0 | 0.6 | 0.0 | 0.5 | 2.1 | 5 |
| PrEP for AGYW | 0.0 | 0.5 | 0.0 | 0.2 | 0.0 | 0.0 | 0.7 | 6 |
| PrEP for MSM | 0.0 | 0.0 | 0.0 | 0.3 | 0.0 | 0.0 | 0.3 | 7 |
| MSM outreach services | 0.0 | 0.0 | 0.0 | 0.3 | 0.0 | 0.0 | 0.3 | 7 |
| Adherence support | 0.0 | 0.0 | 0.0 | 0.3 | 0.0 | 0.0 | 0.3 | 9 |
| **Total score** | **1.3** | **1.5** | **4** | **4.3** | **1.7** | **3** |  |  |

**Table *6*** shows the scores for higher HIV incidence countries. In these countries, VMMC and programs for female sex workers, including PrEP for female sex workers, were the top ranked interventions for the minimum package.

**Table 6.**
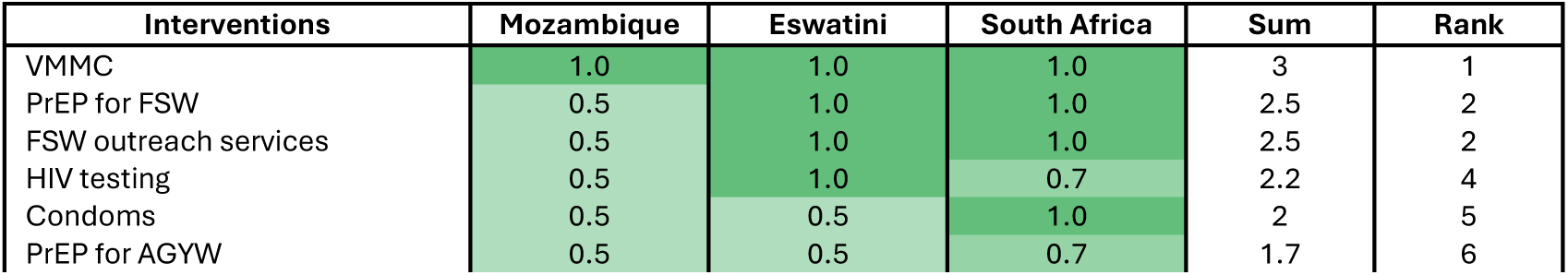
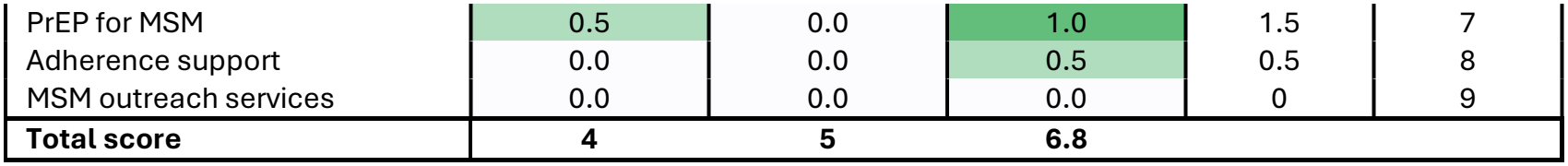
Score of number of interventions in minimum package among higher HIV incidence countries.

| **Interventions** | **Mozambique** | **Eswatini** | **South Africa** | **Sum** | **Rank** |
|---|---|---|---|---|---|
| VMMC | 1.0 | 1.0 | 1.0 | 3 | 1 |
| PrEP for FSW | 0.5 | 1.0 | 1.0 | 2.5 | 2 |
| FSW outreach services | 0.5 | 1.0 | 1.0 | 2.5 | 2 |
| HIV testing | 0.5 | 1.0 | 0.7 | 2.2 | 4 |
| Condoms | 0.5 | 0.5 | 1.0 | 2 | 5 |
| PrEP for AGYW | 0.5 | 0.5 | 0.7 | 1.7 | 6 |
| PrEP for MSM | 0.5 | 0.0 | 1.0 | 1.5 | 7 |
| Adherence support | 0.0 | 0.0 | 0.5 | 0.5 | 8 |
| MSM outreach services | 0.0 | 0.0 | 0.0 | 0 | 9 |
| **Total score** | **4** | **5** | **6.8** |  |  |

Fig 4 demonstrates a moderate linear correlation between national adult HIV incidence and the number (score) of interventions included in the minimum package.

**Fig 4.**
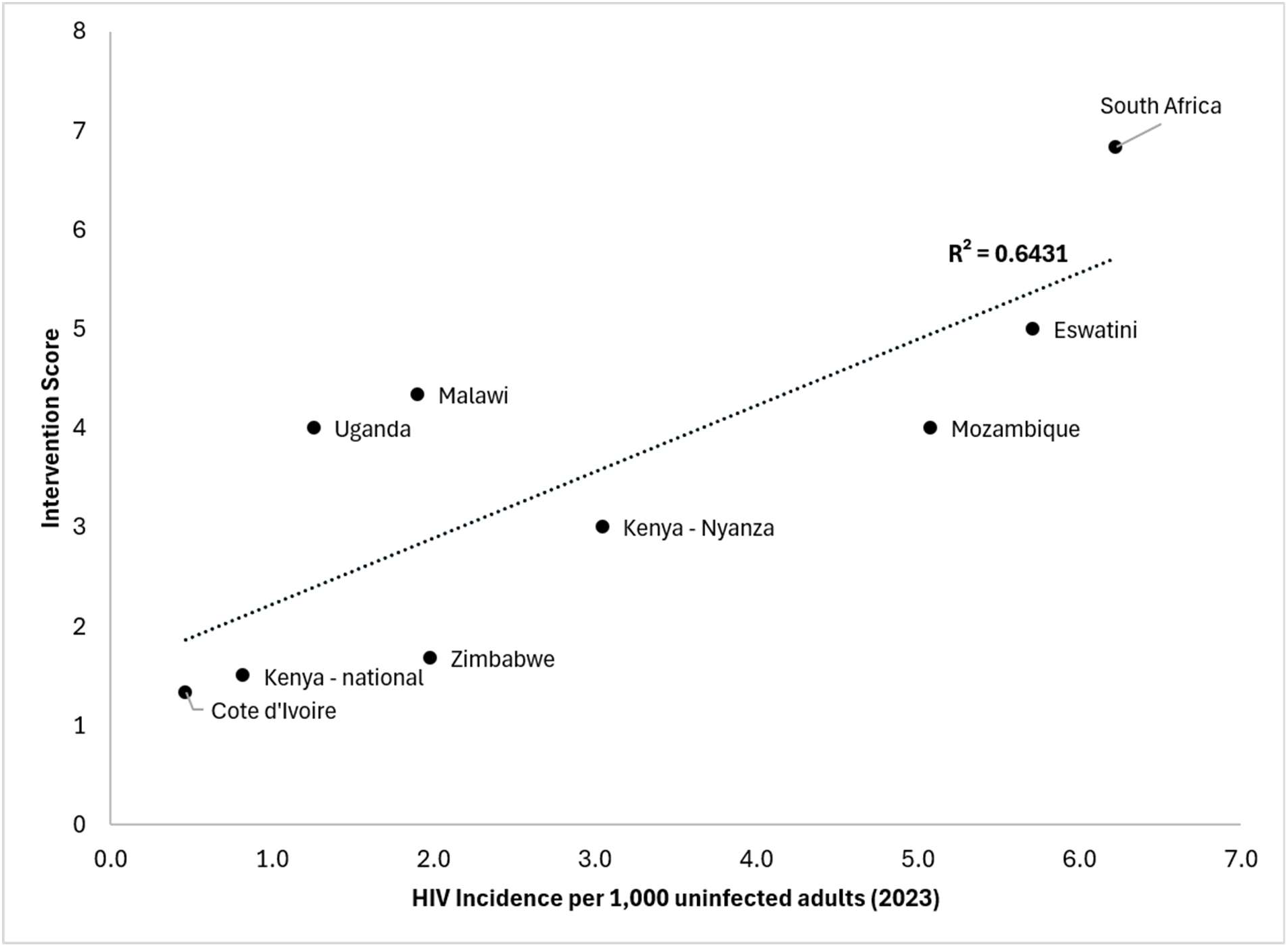
Correlation between number (score) of interventions included in the minimum package and national adult (15-49 years old) HIV incidence per 1,000 uninfected adults (averaged across included models). Score: for each intervention, the number of models including that intervention in the minimum package divided by the number of models that represent that intervention, summed across all interventions.

## Discussion

The purpose of this modeling exercise was to illuminate general concepts related to the HIV interventions needed to reduce HIV incidence across different epidemic contexts in sub-Saharan Africa. In general, there tends to be agreement across models that at least some primary prevention interventions are required for HIV incidence to continue to decline below 2023 levels and that they can also reduce future ART costs. Our analysis also demonstrates that the number of interventions needed in a country to maintain this HIV incidence decline increases with its 2023 adult HIV incidence. We observed no consistent patterns related to countries’ progress toward achieving ART cascade targets, suggesting that HIV incidence was a more informative predictor of intervention necessity than current ART cascade performance. Even in countries with lower HIV incidence (e.g., Côte d’Ivoire and Kenya – national), some primary HIV prevention interventions were still included in the minimum packages. In countries with higher 2023 HIV incidence (Table 6), most interventions were included in the minimum package in at least one model, suggesting that in these countries, the majority of the status quo HIV interventions as of 2024 need to be continued in order for HIV incidence declines to be maintained. No association was found between interventions included in the package and a country’s progress towards meeting ART targets.

Many of the differences in model outcomes within countries can be explained by real uncertainty related to key parameters (e.g., patterns of sexual mixing), about key populations (e.g., size of populations, behavior, etc.), and about how interventions are implemented in practice in each country. This is magnified when looking over the extended timeframe of this exercise. Although attempts were made to standardize inputs and assumptions to the degree possible, we acknowledge that each model handled costs and implemented interventions differently, which also contributed to some of the differences seen across models. This is particularly pronounced for PrEP and condoms.

In the case of PrEP, the landscape of injectables was shifting over the course of the exercise, and the different models had varying ability to adapt the scenarios around PrEP method mix to modify the costs and drugs implemented—with some using cabotegravir and others using lenacapavir. This variation led to challenges in interpreting the results for the oral-only PrEP scenarios versus the PrEP method mix scenarios. While combining these interventions improves the interpretability of the results, it limits the utility of this exercise for examining the possible benefits of injectable PrEP. It is noted that PrEP for AGYW ranks as a lower priority intervention; however, in several model/country combinations it is still included in the minimum package as being necessary to reduce incidence.

With respect to condoms, the models each represent condom programs and use (or non-use) differently, with subsequent variability in the ability to assess the cost of condom interventions (see *S 2. Description of* **Goals model**

**S 3. Description of Optima HIV model**

**S 4. Description of EMOD HIV model**

**S 5. Description of HIV Synthesis model**

**S 6. Description of PopART model**

**S 7. Description of Thanzi la Onse model**

**S *8.* Model interventions** for additional details). This resulted in a wide range of costs and cost-effectiveness outcomes for condoms, impacting the frequency of its inclusion in the minimum package.

In addition, as can be seen in Fig 3, some of the models were not able to explicitly represent testing and adherence programs as separate interventions, and therefore they are implicitly represented in the base scenario. This limits our ability to draw conclusions from this study on the importance of these interventions in maintaining incidence decline. This exercise also produced limited generalizable results on MSM programs. As such, the models might be inconsistently valuing the cost-effectiveness of programs for HIV prevention for MSM in sub-Saharan Africa, which are often very small in scale and targeted at a population that is difficult to measure due to stigma, legal issues, and social pressure for heterosexual marriage [22].

While not the primary focus of this exercise, it is important to highlight that the “worst-case” scenario (which reduced ART coverage by 50%), and the substantial increase in HIV incidence that results, is driven by a lack of treatment. This speaks to a need to prioritize ensuring treatment is in place, including all of the necessary supporting interventions: sustaining HIV testing, investing in monitoring and evaluation to know that treatment is working, ensuring adequate supply chain, and ensuring adequate human resource planning.

This study has several limitations. Due to the HIV Modeling Consortium’s focus on sub-Saharan Africa, this exercise did not assess the structure of HIV programs required for declining incidence in other regions, which have quite distinct epidemic dynamics. In other regions, many countries have HIV transmission that is primarily concentrated among key populations such as MSM and PWID. We would expect some of the key conclusions to differ in settings with very different epidemics. Another limitation was that we had sparse and uncertain data to inform unit costs of FSW and MSM outreach services.

Given the disparity in results among models in each country, this exercise highlights the need for caution when drawing conclusions from single model exercises. This exercise has shown that models do not always predict the same results. While we were unable to pinpoint the specific causes of some of the important differences in model results in this exercise, all of the models are transparent and have open-source code. In addition, all of the involved modeling groups are open to receiving critiques of any model assumptions or features at any time. Active ongoing collaborations between modelers and joint modelling exercises are essential to gradually increase understanding of why results differ and to help reach consensus recommendations. Future joint modelling exercises might also help to clarify and explain some of the remaining sources of uncertainty in the prioritization of primary prevention interventions across countries. While the uncertainty resulting from differing results may be frustrating for policymakers, the understanding generated from model comparisons facilitates better interpretation of the results of each individual model and ultimately supports better funding decisions.

Indeed, the multi-model exercise described here builds directly on two recent multi-model exercises, one led and sponsored by the World Health Organization (informally titled “Last Mile”), and another conducted under the HIV Modeling Consortium: Modelling to Inform HIV Programmes in Sub-Saharan Africa (MIHPSA) Collaboration in collaboration with the <u>East, Central and Southern</u> <u>Africa (ECSA) Health Community</u> [23–25]. While there was substantial overlap in countries and modeling groups between the three exercises, and all three included analyses of cost-effectiveness and impact of prevention, testing, and treatment, the exercises had distinct aims and approaches. The Last Mile exercise drew its modeled scenarios from each country’s national strategic plans, leading to disparate conclusions across countries based on their specific plans. Similarly, the modeling conducted as part of the MIHPSA exercise involved close collaboration with country stakeholders and sought to inform shorter-term country plans. This exercise leveraged many of the stakeholder-informed model inputs and lessons learned from the prior two exercises. It was distinct, however, in that the primary output of interest was the HIV incidence trajectory rather than identification of sets of interventions that fit into available budget envelopes or articulated plans. This exercise also assessed a longer timeframe of 50 years, which led to differences in cost-effectiveness ranking of some interventions, such as VMMC, a one-time intervention that accumulates impact over a client’s lifetime.

In a separate paper, we have conducted a cost-effectiveness analysis of the four scenarios described in this paper [26]. This analysis found that minimum packages of HIV services capable of maintaining HIV control remained cost-effective in all countries, although there were important differences across countries depending on characteristics of the HIV epidemic and the country’s health and economic context. Taken together, the two papers can provide country decision-makers and international funders with different types of inputs to inform their decision-making about how to allocate scarce resources. They also highlight the risk of backsliding on decades of progress made in HIV prevention, diagnosis, and treatment, which would have broader implications, as well as some of the more challenging economic questions related to epidemic control, such as how to value prevention of potentially catastrophic consequences of unknown likelihood, and how to assess the opportunity cost associated with discontinuing programs that could be needed again in the future [27].

## Conclusion

While many modeling studies have explored how interventions should be prioritized among populations within countries, relatively few have examined how global resources should be allocated across countries to promote broad HIV epidemic control. We found that maintaining treatment coverage was essential to prevent HIV epidemic rebound across all mathematical models and settings, while additional primary prevention was required in high-incidence countries. Some prevention options were found to be cost-saving, including in lower-incidence countries, making them attractive investments that can both improve health outcomes and expand the long-term availability of healthcare resources, even if they are not strictly necessary to prevent epidemic resurgence. Our findings reinforce the importance of securing adequate resources for countries with the greatest HIV burden. Looking forward, increasing funding would enable countries to fully leverage the potential of HIV primary prevention to substantially reduce HIV transmission, and move beyond the minimum packages required to merely sustain past gains.

## Supporting information

**S 1. GATHER checklist**

**S 2. Description of Goals model**

**S 3. Description of Optima HIV model**

**S 4. Description of EMOD HIV model**

**S 5. Description of HIV Synthesis model**

**S 6. Description of PopART model**

**S 7. Description of Thanzi la Onse model**

**S 8. Model interventions**

**S 9. Intervention unit costs**

**S 10. HIV incidence (15-49 years) results by scenario, model, and year**

## Roles of authors

**Conceptualization:** KK, DD, AP, PR

**Methodology:** AP, JS, LBM, RMH, TM, RG, RE, DTC, EM, MP, DD, MR, KK

**Modeling:** HIV Synthesis: AP, JS, LBM; Optima HIV: RMH, ALB, DTB; Thanzi la Onse: TM; Goals: RG, RE; EMOD HIV: DTC, EM, AB, MK; PopART-IBM: MP

**Data interpretation:** KK, MR, MNC, AP, JS, LBM, RMH, TM, RG, RE, DTC, EM, MP, DD, PR

**Writing – Original Draft Preparation:** MNC, MR, KK

**Writing – Review & Editing:** MNC, MR, KK, AP, JS, LBM, RMH, ALB, DTB, TM, RG, RE, DTC, EM, MP, DD, PR

## Acknowledgments

Models used in this exercise leveraged calibration, country engagement, and model harmonization as part of the WHO Last Mile and Modelling to Inform HIV Programmes in Sub-Saharan Africa (MIHPSA) multi-model exercises.

The **Goals Model** was developed by Avenir Health with funding from UNAIDS, WHO, the Global Fund to Fight AIDS, Tuberculosis, and Malaria, and the Gates Foundation.

**PopART-IBM** was developed as part of the HPTN 071 (PopART) trial in Zambia and South Africa, and has also been applied in Rakai, Uganda and Manicaland, Zimbabwe.

The **Optima HIV** software was conceptualized and developed by the Optima Consortium for Decision Science with technical input from the World Bank.

The **HIV Synthesis** model was co-developed by Andrew Phillips, Valentina Cambiano, Loveleen Bansi-Matharu, Jenny Smith and Matthew Hickey at the Institute for Global Health, University College London.

The **Thanzi La Onse Model** is a part of the Thanzi La Onse (Health for All) Collaboration, funded by Wellcome (and formerly GCRF and UKRI).

The **EMOD HIV** model was originally developed by the Institute for Disease Modeling (IDM) with funding from the Gates Foundation. The version used in this analysis incorporates modifications and extensions developed jointly by New York University and the University of South Africa, funded by the Gates Foundation. Calibrations for Kenya were conducted by NYU Grossman School of Medicine in collaboration with the Kenya Ministry of Health, with support from the U.S. National Institutes of Health under award numbers R01MH124478, RF1MH130238, and R01AI179417.

## Data Availability

Model inputs and outputs are available in the supplemental appendix. The model software used in this exercise can be downloaded from the websites below:

***Goals model***: https://www.avenirhealth.org/software-spectrum.php with default data included in the installation of this open-access software package and individual country files available at www.UNAIDS.org

***EMOD HIV***: http://hivmodeling.org/model-database/emod-hiv and source code: https://github.com/EMOD-Hub/EMOD

***HIV Synthesis***: https://figshare.com/articles/software/hiv_synthesis_oral_prep_figshare_sas/19500584

***Optima HIV***: https://optimamodel.com/hiv/ and source code: https://github.com/optimamodel/optima

***PopART-IBM***: https://github.com/BDI-pathogens/POPART-IBM

***Thanzi La Onse***: https://www.tlomodel.org/ and source code: https://github.com/UCL/TLOmodel

## S1. GATHER Checklist for ‘HIV control in an era of severe resource constraints: a multi-model analysis of the minimum package needed to sustain HIV incidence reductions across epidemiological settings in sub-Saharan Africa’

| **Item #** | **Checklist item** | **Where reported** |
|---|---|---|
| **Objectives and funding** |  |  |
| **1** | Define the indicator(s), populations (including age, sex, and geographic entities), and time period(s) for which estimates were made. | Paragraph 1-2 of "Study design" in ‘Methods’ section |
| **2** | List the funding sources for the work. | Financial disclosure statement |
| **Data Inputs** |  |  |
| *For all data inputs from multiple sources that are synthesized as part of the study:* |  |  |
| **3** | Describe how the data were identified and how the data were accessed. | This study did not collect primary data. |
| **4** | Specify the inclusion and exclusion criteria. Identify all ad-hoc exclusions. | NA |
| **5** | Provide information on all included data sources and their main characteristics. For each data source used, report reference information or contact name/institution, population represented, data collection method, year(s) of data collection, sex and age range, diagnostic criteria or measurement method, and sample size, as relevant. | S2-S7 |
| **6** | Identify and describe any categories of input data that have potentially important biases (e.g., based on characteristics listed in item 5). | For models that are parameterized using routine program monitoring data, the program data are known to have biases such as over-or under-reporting. To the degree possible, modelers correct for these biases during model calibration. |
| *For data inputs that contribute to the analysis but were not synthesized as part of the study:* |  |  |
| **7** | Describe and give sources for any other data inputs. | Described in ‘Methods' section and S2-S7 |
| *For all data inputs:* |  |  |
| **8** | Provide all data inputs in a file format from which data can be efficiently extracted (e.g., a spreadsheet rather than a PDF), including all relevant meta-data listed in item 5. For any data inputs that cannot be shared because of ethical or legal reasons, such as third-party ownership, provide a contact name or the name of the institution that retains the right to the data. | Table 3, Supplementary Table 2, and Supplementary Table 3 |
| **Data analysis** |  |  |
| **9** | Provide a conceptual overview of the data analysis method. A diagram may be helpful. | Described in the 'Analysis' section of the 'Methods' section |
| **10** | Provide a detailed description of all steps of the analysis, including mathematical formulae. This description should cover, as relevant, data cleaning, data pre-processing, data adjustments and weighting of data sources, and mathematical or statistical model(s). | Described in the ‘Methods’ section, S2-S7 |
| **11** | Describe how candidate models were evaluated and how the final model(s) were selected. | 1st paragraph in the 'Models included' section of the ‘Methods’ section |
| **12** | Provide the results of an evaluation of model performance, if done, as well as the results of any relevant sensitivity analysis. | Given the complexity of this analysis with multiple models and countries, no model evaluation or sensitivity analyses were conducted. However, uncertainty is represented through the use of multiple models and countries. |
| **13** | Describe methods for calculating uncertainty of the estimates. State which sources of uncertainty were, and were not, accounted for in the uncertainty analysis. | This study did not explicitly calculate uncertainty of HIV incidence in each model and scenario. Instead the use of multiple models in each country was used to represent uncertainty. |
| **14** | State how analytic or statistical source code used to generate estimates can be accessed. | Data Availability section |
| **Results and Discussion** |  |  |
| **15** | Provide published estimates in a file format from which data can be efficiently extracted. | Supplementary Table 4 |
| **16** | Report a quantitative measure of the uncertainty of the estimates (e.g. uncertainty intervals). | This study used multiple models to represent uncertainty |
| **17** | Interpret results in light of existing evidence. If updating a previous set of estimates, describe the reasons for changes in estimates. | 1st paragraph in ‘Discussion’ section |
| **18** | Discuss limitations of the estimates. Include a discussion of any modelling assumptions or data limitations that affect interpretation of the estimates. | 7th paragraph of Discussion’ section |

## S2. Description of the Goals Model

### Introduction

Goals is a deterministic compartmental HIV epidemic simulation model that estimates new HIV infections arising from behaviors of distinct risk groups and includes HIV treatment and prevention interventions (both bio-medical and behavioral) interventions. The model tracks people with HIV (PWH) over time by CD4 count and ART status. Disease progression parameters that determine rates of CD4 decline and mortality of those not on ART are specified by CD4 count. For those on ART, mortality is dependent on age, sex, CD4 count at treatment initiation and duration on treatment. The model is part of the Spectrum software suite [1] and uses the same model of HIV disease progression, mortality, and vertical HIV transmission as the AIDS Impact Module most countries use to make estimates as part of the UNAIDS annual estimation process [2]. The Goals model has been described in detail elsewhere [3–5].

### Model structure

The Goals model divides the adult population ages 15–49 years by gender and risk group: not sexually active, low-risk stable couples, medium-risk people with multiple or non-regular partners, female sex workers and male clients, men who have sex with men, and people who inject drugs. It calculates new infections by sex and risk group as a function of behaviors and epidemiological factors such as prevalence among partners and stage of infection. The risk of transmission is determined by behaviors (number of partners, number of contacts per partner, and condom use) and biomedical factors (use of antiretroviral agents, male circumcision, prevalence of other sexually transmitted infections). Interventions can change any of these factors and affect the future course of the epidemic. Interventions with either a behavioral or biomedical effect on HIV/AIDS transmission are modeled, including behavior change through outreach; education and communication interventions; and biomedical interventions such as condom distribution, voluntary medical male circumcision (VMMC), ART, preexposure prophylaxis, microbicides, and vaccines.

### Data inputs

The Goals model is built on top of HIV epidemic models prepared by national HIV estimates teams as part of the annual UNAIDS HIV estimation process, so that Goals uses the same demographic, epidemiological, and programmatic inputs that countries use to make their estimates. Demographic inputs (the 1970 population by age and sex, total and age-specific fertility rates, age– and sex-specific mortality, and net migration by age and sex) are derived from the UN Population Division’s World Population Prospects 2024 revision [6], but may be modified by national HIV estimates teams to better-align with national demographic data. Epidemiological inputs that specify HIV disease progression through CD4 categories, mortality rates on and off ART, and rates of vertical HIV transmission on or off treatment are described elsewhere [7].

The Goals model uses a mechanistic representation of HIV transmission in place of statistical HIV incidence models that countries use to make their national estimates. This mechanistic model requires inputs to specify the size and HIV risk in each population group. The proportions of the 15-49 population who are FSW, MSM, or PWID were obtained from a systematic review and analysis by Stevens and colleagues [8], while the proportion of men who are clients of sex workers was obtained from an analysis of household survey data by Hodgins and colleagues [9]. Proportions of the 15-49 population who are sexually inactive, or who have multiple or non-regular partners, were taken from the most recent Demographic and Health Survey (DHS) in each country. The remainder of the 15-49 population were assumed to be members of stable partnerships. Annual numbers of sexual partners are assumed to be highest among FSW and their clients, intermediate among MSM and people with multiple or non-regular partners, and lowest at exactly one sexual partner per year among people in stable partnerships. Numbers of sex acts per partner per year and prevalence of unsafe injecting practices among PWID are calibrated during model fitting (Table S1).

HIV transmission probabilities in Goals vary by type of sex (male-to-female, female-to-male, or between MSM), HIV infection stage (primary, asymptomatic, or symptomatic), presence of absence of other STIs (Table S1), as well as HIV treatment or use of biomedical HIV prevention methods ( Table S2). Routine program data on numbers of people who received ART by age (<15 or 15+) and sex, numbers of women who received PMTCT services, and the results of routine viral load monitoring are entered into Spectrum by national estimates teams based on reporting to their health management information systems. Male circumcision time trends in Goals are aligned to reporting from household surveys. PrEP use is based on routine reporting to UNAIDS [10], and coverage of key populations services was obtained from the UNAIDS KP Atlas [11]. Data on condom use at last sex for general population groups (people in stable couples, or with multiple or non-regular partners) was taken from the most recent DHS in each country, while condom use in key populations was taken from IBBS reporting through the UNAIDS KP Atlas [11].

### Model calibration

We fitted the Goals model to data on HIV prevalence in the 15-49 population from household surveys (e.g., DHS, AIS, PHIA), key population studies (e.g., IBBS), and to national HIV prevalence trends from the 2025 round of UNAIDS HIV estimates [12]. Fitting was done within a Bayesian framework. The prior distribution on calibrated model parameters was defined as the product of marginal prior distributions specified on each parameter listed in Table S1. The likelihood model is described below. The model was fitted by using Nelder-Mead simplex search [13] to find parameter values that maximized the log-posterior (i.e., the sum of the log-transformed prior and likelihood).

We formulated the likelihood using a binomial model, i.e., the number of people who tested positive for HIV is assumed to be binomially distributed given the number of people tested in each survey or study datapoint. We assume each datapoint is conditionally independent given the Goals model outputs, so that the joint (log-)likelihood of all HIV prevalence data in a country is just the sum of the log-transformed likelihoods for each datapoint. We obtained data on the 15-49 population by sex from household surveys. We calculated the likelihood for household surveys using the effective sample size (rather than the raw number of people tested) to account for the complex survey designs. Household survey data on men who reported that they ever paid for sex was also used to calibrate HIV prevalence in clients of sex workers, and were obtained from a published report by Hodgins and colleagues [9]. Data on FSW, MSM, and PWID were obtained from a systematic effort to collate key population data in sub-Saharan Africa [8] (available online at https://shiny.dide.ic.ac.uk/kp-data/) and 2024 prevalence data for Kenya and South Africa reported through the UNAIDS KP Atlas [11]. Most key population prevalence data were from IBBS’s done at multiple urban sites within each country. When available, we calibrated Goals to site-level data rather than to pooled national estimates from surveys to better account for variance between sites in any one IBBS. Finally, we also included official national HIV prevalence time series estimates in model calibration to ensure that Goals aligns with official estimates. These prevalence estimates, by year and sex, were treated as nationally representative surveys that sampled 10,000 participants so that the binomial likelihood could be used. In most locations we used the national HIV prevalence time series from the start of the HIV epidemic through 2024 (Table S3). Models for Kenya (national) and Uganda were fitted just to relatively recent national HIV prevalence trends (for 2003-2024 and 2004-2024, respectively) due to challenges aligning Goals to recent HIV prevalence while also matching the early epidemic.

### Availability

The Goals model is available for download free of charge from the Avenir Health website as a module in the Spectrum software at https://avenirhealth.org/software-spectrum.html.

**Table S1.** Goals model parameters varied during calibration.

| **Parameter** | **Prior distribution (mean, std. dev.)** | **CIV** | **KEN National** | **KEN Nyanza** | **MOZ** | **MWI** | **SWZ** | **UGA** | **ZAF** | **ZWE** | **Sources** |
|---|---|---|---|---|---|---|---|---|---|---|---|
| Probability of HIV transmission per sex act during asymptomatic HIV infection (female to male) | Beta<br>(0.118%,0.04%) | 0.089% | 0.106% | 0.175% | 0.078% | 0.040% | 0.134% | 0.243% | 0.029% | 0.071% | [14-16] |
| HIV transmission multiplier for male to female transmission | Gamma<br>(1.8, 0.3) | 1.41 | 1.84 | 1.98 | 2.25 | 3.43 | 2.09 | 2.42 | 2.78 | 3.03 | [14] |
| HIV transmission multiplier for STI coinfection | Gamma<br>(10, 2) | 12.15 | 28.19 | 18.14 | 12.30 | 19.86 | 22.44 | 12.11 | 20.38 | 27.80 | [14, 17, 18] |
| HIV transmission multiplier for MSM sex | Gamma<br>(1.6, 1) | 0.97 | 0.64 | 0.50 | 1.02 | 0.95 | 0.34 | 1.48 | 3.09 | 0.97 | [19] |
| HIV transmission multiplier during primary HIV infection, relative to asymptomatic infection | Gamma<br>(9.2, 10) | 44.51 | 48.27 | 10.14 | 11.89 | 11.11 | 19.08 | 29.09 | *9.20†* | 8.92 | [14, 20] |
| HIV transmission multiplier during symptomatic HIV infection, relative to asymptomatic infection | Gamma<br>(7.3, 1) | 1.13 | 2.52 | *2.00†* | 5.42 | 4.59 | 4.52 | 0.88 | *7.30†* | 2.39 | [14, 20] |
| Initial epidemic pulse: HIV prevalence when HIV is first introduced into the modeled population | Beta<br>(0.31%, 0.1%) | 0.20% in 1980 | 0.28% in 1980 | *0.20% in 1980†* | 0.25% in 1980 | 0.24% in 1978 | 0.03% in 1985 | 0.38% in 1972 | 0.02% in 1983 | 1.35% in 1982 | Assumed |
| Sex acts per partner per year, stable couples | Gamma<br>(67, 14) | 65.90 | 23.14 | 29.87 | 40.99 | 5.39 | 13.83 | 0.59 | 64.01 | 31.39 | Unpublished analysis of Demographic and Health Survey data, Avenir Health, 2017 |
| Sex acts per partner per year, people with multiple or non-regular partners | Gamma<br>(22.33, 4.67) | 25.92 | 15.22 | *35.00†* | 28.41 | 27.57 | 52.94 | 5.25 | 44.26 | 18.32 | Unpublished analysis of Demographic and Health Survey data, Avenir Health, 2017 |
| Sex acts per partner per year, female sex workers and male clients | Gamma<br>(2, 2) | 2.20 | 1.41 | 4.08 | 2.71 | 3.36 | 1.21 | 2.43 | 15.93 | 7.65 | Assumed |
| Sex acts per partner per year, MSM partnerships | Gamma<br>(22.33, 4.67) | 18.13 | 24.97 | 20.62 | 18.92 | 20.43 | 37.15 | 4.75 | 17.46 | 27.94 | Assumed same as multiple/non-regular partners |
| Percent of PWID who share needles | Beta<br>(50%, 8.33%) | 37.1% | 38.9% | 40.7% | 57.4% | 37.4% | 38.0% | 57.9% | 36.6% | 38.3% | Assumed |
| Condom use and STI prevalence decline: Growth rate parameter | Gamma<br>(0.34, 0.25) | 0.56 | 0.74 | 0.56 | 0.32 | 0.41 | 0.49 | 0.59 | 0.83 | 0.95 | Assumed |
| Condom use and STI prevalence decline: Location parameter. | Gamma<br>(0.28, 0.25) | 0.02 | 0.02 | 0.11 | 0.15 | 0.003 | 0.66 | 0.01 | 0.13 | 0.55 | Assumed |
| Condom use and STI prevalence decline: Years until trends stabilize after changes begin. | Normal<br>(27.57, 2.8) | 23.15 | 18.75 | 25.82 | 27.02 | 16.72 | 30.40 | 13.69 | 29.71 | 29.50 | Assumed |

†Parameter not varied during calibration for this location; fixed at the value shown.
CIV, Côte d’Ivoire; KEN, Kenya; MOZ, Mozambique; MWI, Malawi; SWZ, Eswatini; UGA, Uganda; ZAF, South Africa; ZWE, Zimbabwe.

**Table S2.** Effectiveness of HIV prevention interventions in the Goals model. This table is restricted to just the interventions assessed in the present analysis. See Stover *et al*. for a more comprehensive listing [4].

| **Intervention** | **Effectiveness** | **Effect** | **Source** |
|---|---|---|---|
| Condom use | 80% | Reduction in transmission per act | [21] |
| Voluntary medical male circumcision | 60% | Reduction in transmission per act | [22-24] |
| ART with viral suppression | 100% | Reduction in transmission per act | [25-28] |
| PrEP<br>Daily Oral<br>6-month injectable | 74%<br>96% | Reduction in transmission per act | [29-34]<br>[35, 36] |
| Sex worker outreach | 40% (29%-50%) | OR for change in condomless sex | Avenir Health analysis |
| MSM outreach | 34% (10%-58%) | OR for change in condomless sex | Avenir Health analysis |

**Table S3.**
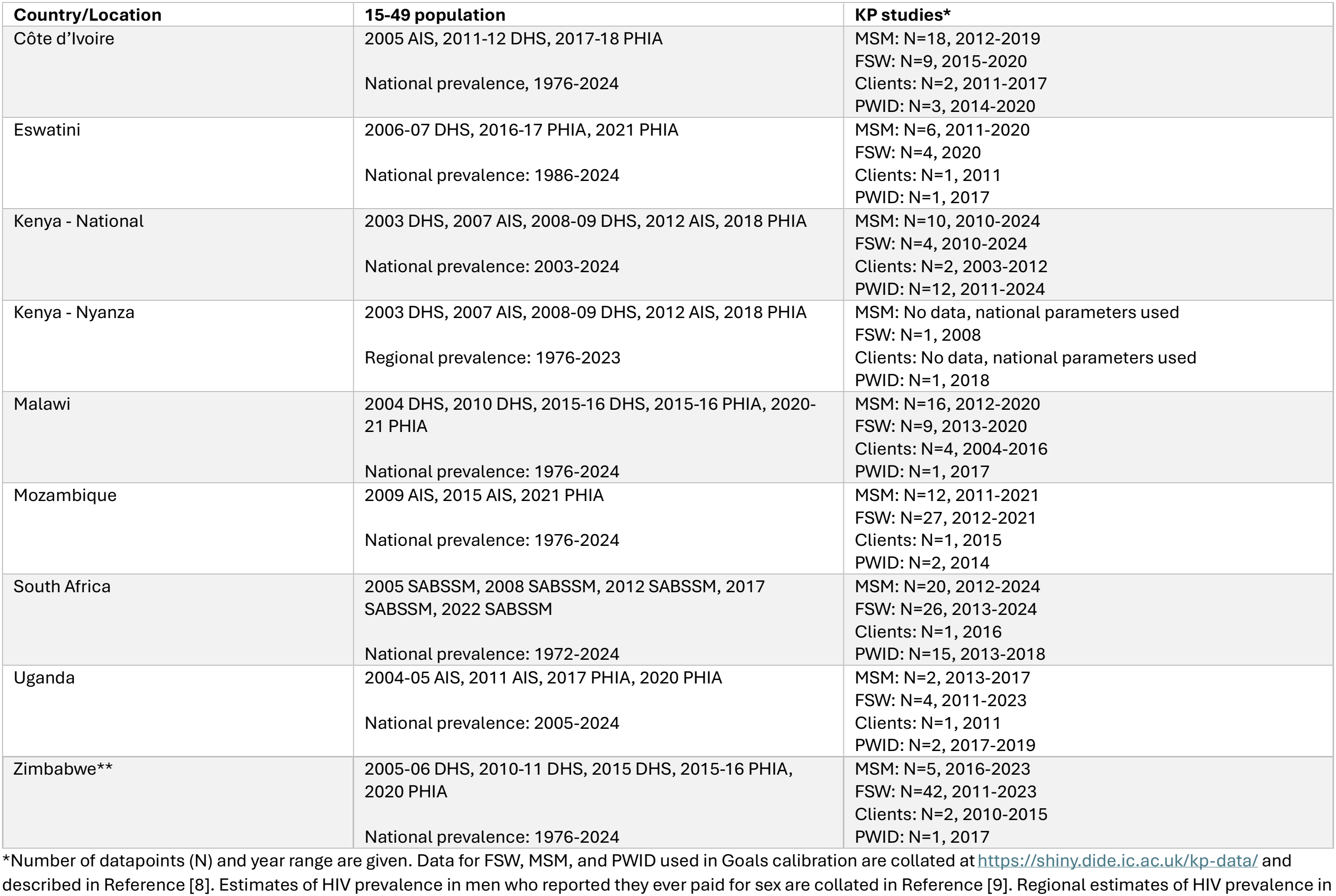
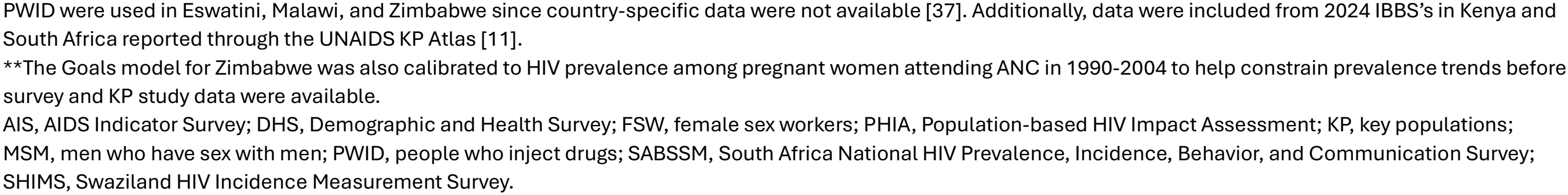
Summary of HIV prevalence data used to calibrate Goals.

## S3. Description of the Optima HIV Model

### Introduction

Optima HIV is a deterministic compartmental model that tracks the transmission of HIV among and between population groups, stratified by context-dependent age and behavioural risk. It captures biological transmission probabilities, CD4 progression and recovery, as well as injecting and sexual behavior. It dynamically tracks people at risk for HIV as well as people living with HIV as they move across clinical categories, disease states, age and risk groups. For people living with HIV, it tracks their probability of being diagnosed, ART status and whether those on treatment are virally suppressed. Optima’s key feature is its ability to optimize resource allocation by combining programmatic, costing, and epidemiological data to minimize cost to meet key HIV epidemic targets, and maximize impact within a limited budget.

### Model structure

The risks of transmitting, acquiring, and dying from HIV depend on a host of different factors that can vary across the population, across partnerships, and over time. In the Optima HIV epidemic model, the population is stratified in three different ways to reflect this variation: 1) by demographic and/or risk group, 2) by health/disease state (stratified by CD4 count category), and 3) by stage of care. For example, a given person might be a female sex worker (their population) and be living with HIV with a CD4 count of 350–500 (their health state), and currently be linked to care but not on treatment (their care state).

Optima HIV models seven states related to the care and treatment cascade (susceptible, undiagnosed, diagnosed and never linked to care, in care and not receiving ART, receiving ART and not achieved virally suppression, receiving ART and achieved virally suppression, and lost-to-follow-up). Among male populations, the susceptible compartment is further divided into those who have been circumcised versus those who have not been circumcised. All infected stages are further disaggregated into six CD4-related health states. Taken together, this gives 38 health and care states (Figure 0-1; circumcised compartments modelled for male populations only and not shown).

**Figure 0-1.**
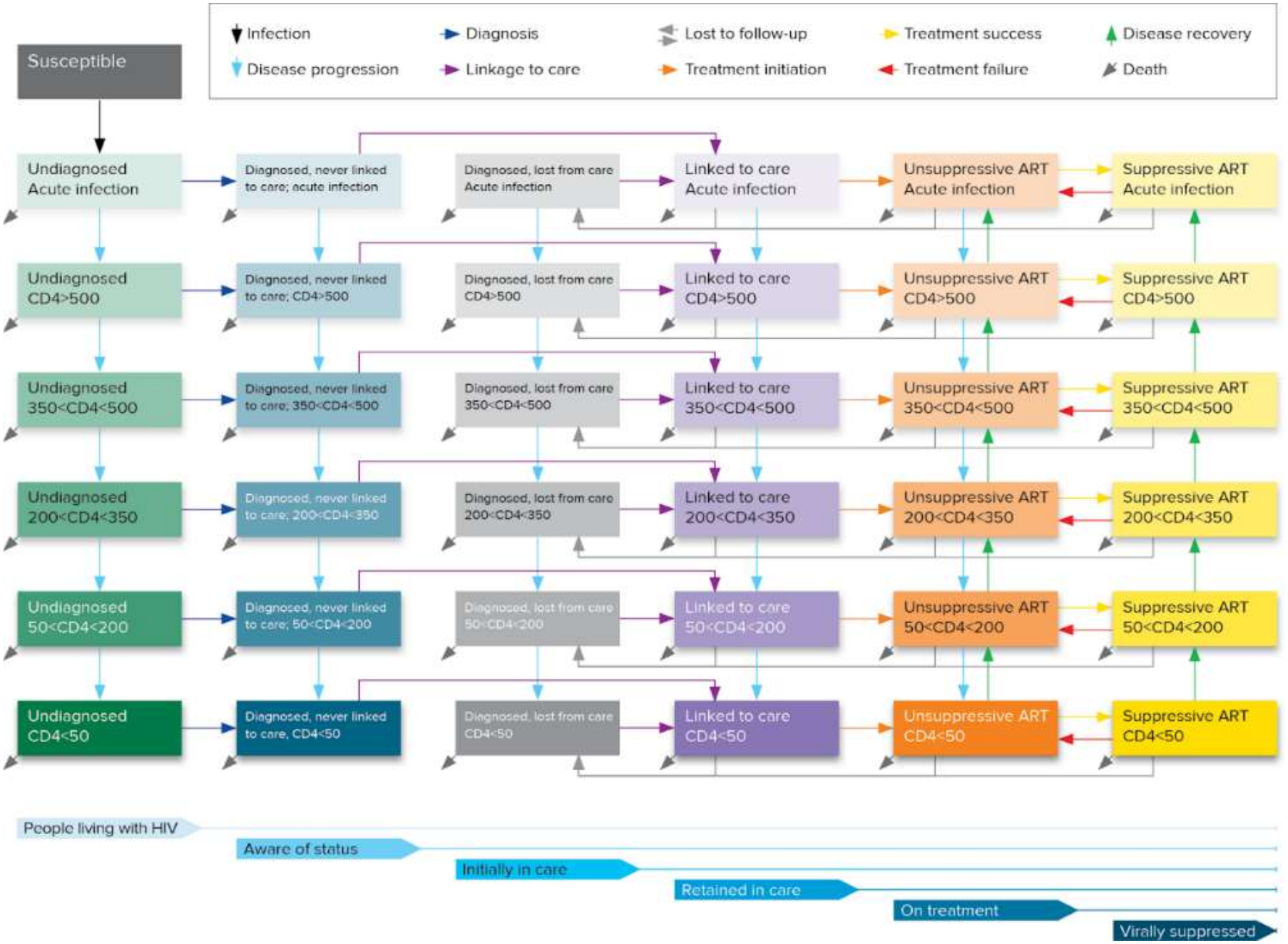
Optima HIV model structure.

### Data inputs

This model is informed by the latest evidence on HIV transmission, disease progression, and the impact of HIV interventions on both. Table 0-1 lists all model assumptions with associated references found in the <u>Optima HIV Vol. VI. Parameter Data Sources</u>.

Three different types of HIV transmission are modelled: transmission between sexual partners, transmission via sharing injecting equipment, and mother-to-child transmission. The input data associated with populations, sexual partnerships, injecting partnerships, and births are outlined in Table 0-1 and Table 0-2.

**Table 0-1.**
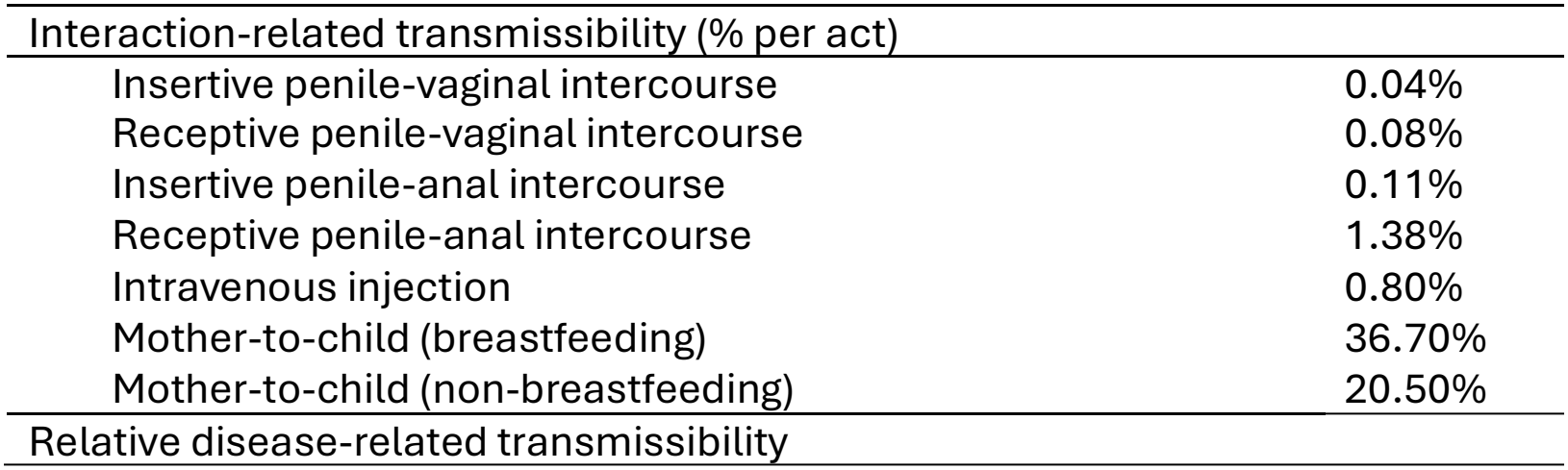
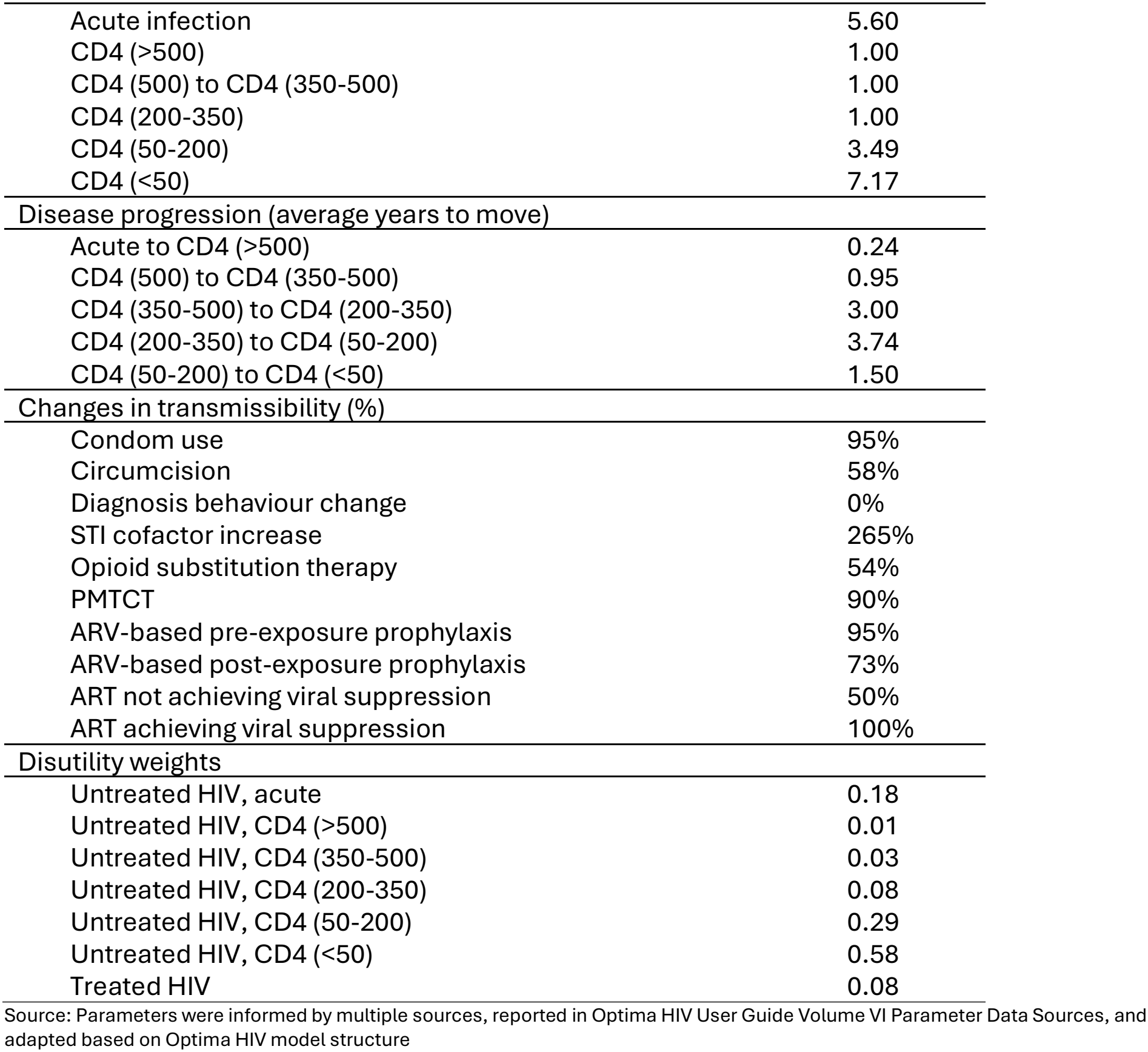
Model parameters: transmissibility, disease progression and disutility weights.

| Interaction-related transmissibility (% per act) |  |
|---|---|
| Insertive penile-vaginal intercourse | 0.04% |
| Receptive penile-vaginal intercourse | 0.08% |
| Insertive penile-anal intercourse | 0.11% |
| Receptive penile-anal intercourse | 1.38% |
| Intravenous injection | 0.80% |
| Mother-to-child (breastfeeding) | 36.70% |
| Mother-to-child (non-breastfeeding) | 20.50% |
| Relative disease-related transmissibility |  |
| Acute infection | 5.60 |
| CD4 (>500) | 1.00 |
| CD4 (500) to CD4 (350-500) | 1.00 |
| CD4 (200-350) | 1.00 |
| CD4 (50-200) | 3.49 |
| CD4 (<50) | 7.17 |
| Disease progression (average years to move) |  |
| Acute to CD4 (>500) | 0.24 |
| CD4 (500) to CD4 (350-500) | 0.95 |
| CD4 (350-500) to CD4 (200-350) | 3.00 |
| CD4 (200-350) to CD4 (50-200) | 3.74 |
| CD4 (50-200) to CD4 (<50) | 1.50 |
| Changes in transmissibility (%) |  |
| Condom use | 95% |
| Circumcision | 58% |
| Diagnosis behaviour change | 0% |
| STI cofactor increase | 265% |
| Opioid substitution therapy | 54% |
| PMTCT | 90% |
| ARV-based pre-exposure prophylaxis | 95% |
| ARV-based post-exposure prophylaxis | 73% |
| ART not achieving viral suppression | 50% |
| ART achieving viral suppression | 100% |
| Disutility weights |  |
| Untreated HIV, acute | 0.18 |
| Untreated HIV, CD4 (>500) | 0.01 |
| Untreated HIV, CD4 (350-500) | 0.03 |
| Untreated HIV, CD4 (200-350) | 0.08 |
| Untreated HIV, CD4 (50-200) | 0.29 |
| Untreated HIV, CD4 (<50) | 0.58 |
| Treated HIV | 0.08 |

Source: Parameters were informed by multiple sources, reported in Optima HIV User Guide Volume VI Parameter Data Sources, and adapted based on Optima HIV model structure

**Table 0-2.** Model parameters: treatment recovery and CD4 changes due to ART, and death rates.

| Treatment recovery due to suppressive ART (average years to move) |  |
|---|---|
| CD4 (350-500) to CD4 (>500) | 2.20 |
| CD4 (200-350) to CD4 (350-500) | 1.42 |
| CD4 (50-200) to CD4 (200-350) | 2.14 |
| CD4 (<50) to CD4 (50-200) | 0.66 |
| Time after initiating ART to achieve viral suppression (years) | 0.20 |
| CD4 change due to non-suppressive ART (%/year) |  |
| CD4 (500) to CD4 (350-500) | 3% |
| CD4 (350-500) to CD4 (>500) | 15% |
| CD4 (350-500) to CD4 (200-350) | 10% |
| CD4 (200-350) to CD4 (350-500) | 5% |
| CD4 (200-350) to CD4 (50-200) | 16% |
| CD4 (50-200) to CD4 (200-350) | 12% |
| CD4 (50-200) to CD4 (<50) | 9% |
| CD4 (<50) to CD4 (50-200) | 11% |
| Death rate (% HIV-related mortality per year) |  |
| Acute infection | 0% |
| CD4 (>500) | 0% |
| CD4 (350-500) | 1% |
| CD4 (200-350) | 1% |
| CD4 (50-200) | 6% |
| CD4 (<50) | 32% |
| Relative death rate on ART achieving viral suppression | 23% |
| Relative death rate on ART not achieving viral suppression | 49% |

Source: Parameters were informed by multiple sources, reported in Optima HIV User Guide Volume VI Parameter Data Sources, and adapted based on Optima HIV model structure

Country-specific and time-varying epidemiological, behavioral and programmatic data informing the Optima HIV model for participating countries were sourced from national records, surveys and other studies supplemented by expert advice from stakeholder consultations (Table 0-3).

**Table 0-3.** Modeled setting-specific parameters in Optima HIV analyses and key sources.

| **Parameter** | **Source** |
|---|---|
| Population size* | Age and gender stratified population sizes from the United Nations World Population Prospects 2024 (or latest year at time of work)<sup>1</sup> or country-preferred estimates.<br>Population sizes for key populations are estimated through population size estimation studies, census (populations in prisons), or expert opinion. |
| HIV prevalence by population groups* | HIV prevalence data values are used as the primary point of reference during calibration. Values are taken from a combination of primary research including survey data, where available, and expert opinion/assumptions where no data exists. |
| Other epidemiology*<br>▪ Percentage of people who die from non-HIV-related causes per year<br>▪ Prevalence of any ulcerative STIs<br>▪ Tuberculosis prevalence | Background mortality is taken from World Population Prospects, with supplementary comorbidity information from WHO reports for TB prevalence and behavioral surveys for STI prevalence. |
| Testing and treatment*<br>▪ Percentage of population tested for HIV in the last 12 months<br>▪ Probability of a person with CD4<200 being tested per year<br>▪ Number of people on treatment<br>▪ Proportion of exposure events covered by ARV-based pre-exposure prophylaxis (PrEP)<br>▪ Proportion of exposure events covered by ARV-based post-exposure prophylaxis<br>▪ Number of women on PMTCT (Option B/B+)<br>▪ Birth rate (births per woman per year)<br>▪ Percentage of HIV-positive women who breastfeed | The percentage of the population tested per year represents the likelihood that someone with an undiagnosed HIV infection will be diagnosed over the course of a year. As such inputs may be adjusted as part of calibration to match the proportion of new HIV acquisitions estimated to be diagnosed in each year, while maintaining trends in reported testing percentages. Sources include IBBS and household surveys.<br>PrEP person-coverage adjusted to proportion of exposure events covered according to the type of coverage data available, PrEP modality, average continuation, adherence, and relative risk of those on PrEP compared to those not on PrEP. |
| Optional indicators*<br>▪ Number of HIV tests per year<br>▪ Number of HIV diagnoses per year<br>▪ Modeled estimate of new HIV acquisitions per year<br>▪ Modeled estimate of HIV prevalence<br>▪ Modeled estimate of number of PLHIV<br>▪ Number of HIV-related deaths<br>▪ Number of people initiating ART each year<br>▪ PLHIV aware of their status (%)<br>▪ Diagnosed PLHIV in care (%)<br>▪ PLHIV in care on treatment (%)<br>▪ Pregnant women on PMTCT (%)<br>▪ People on ART with viral suppression (%) | Data entered in this section of the Optima HIV databook are not used by the model directly to generate output. These inputs allow comparison points to be entered from other reliable sources or models in order to ensure consistency. In this case Optima output were compared to Spectrum findings that have already been approved nationally through a consultative process. |
| Cascade*<br>▪ Average time taken to be linked to care (years) (by population groups)<br>▪ Average time taken to be linked to care for people with CD4<200 (years)<br>▪ Percentage of people in care who are lost to follow-up per year (%/year)<br>▪ Percentage of people with CD4<200 lost to follow up (%/year)<br>▪ Percentage of people lost to follow-up who are returned to care per year (%/year)<br>▪ Viral load monitoring (number/year)<br>▪ Proportion of those with identified viral load failure who are provided with effective adherence support or a successful new regimen (%/year)<br>▪ Treatment failure rate | Cascade parameters informed by programmatic data and expert opinion. |
| Sexual behaviors*<br>▪ Average number of acts with regular partners per person per year<br>▪ Average number of acts with casual partners per person per year<br>▪ Average number of acts with transactional partners per person per year<br>▪ Percentage of people who used a condom at last act with regular partners<br>▪ Percentage of people who used a condom at last act with casual partners<br>▪ Percentage of people who used a condom at last act with transactional partners<br>▪ Percentage of males who have been traditionally circumcised<br>▪ Number of voluntary medical male circumcisions | Sources for sexual behavior include IBBS and household surveys. Number of voluntary medical male circumcisions informed by programmatic data. |
| Injecting behaviors*<br>▪ Average number of injections per person per year<br>▪ Percentage of people who receptively shared a needle/syringe at last injection<br>▪ Number of people who inject drugs who are on opioid substitution therapy | Sources for injecting behavior include IBBS and other survey data. |
| Partnerships and transitions<br>▪ Interactions between regular partners<br>▪ Interactions between casual partners<br>▪ Interactions between transactional partners<br>▪ Interactions between people who inject drugs<br>▪ Birth<br>▪ Aging<br>▪ Risk-related population transitions (average number of years before movement) | Informed by population definitions and behavioral survey data. Aging rates based on demographics in United Nations World Population Prospects 2022 (or latest year at time of work).<br>Risk transitions account for temporal behaviors and risks as well as overlap between population groups. |
| Migration*<br>▪ Percentage of people who emigrate per year<br>▪ Number of people who immigrate into population per year<br>▪ HIV prevalence of immigrants into population per year<br>▪ Proportion of people living with HIV who immigrate who are diagnosed prior to arrival | Optionally included depending on significance to epidemic and available data. Sources for numbers of emigrants and immigrations based on United Nations World Population Prospects or national reports. Estimates for HIV prevalence and diagnosis among migrants informed by programmatic or survey data. |

ART, antiretroviral treatment; IBBS, integrated biological behavioral surveillance surveys; PLHIV, people living with HIV; PMTCT, prevention of mother-to-child transmission (vertical transmission); STI, sexually transmitted infection
\*Values can be defined annually for each year

### Model calibration

The aim of calibration is to align model outputs to available epidemiological data and official country estimates based on other models (e.g. Spectrum, AIDS Epidemic Model [AEM]) as best as possible given the underlying model structure and assumptions. The main calibration parameters used for Optima HIV are ‘initial prevalence’ (the percentage of each population with HIV in the first-time step of the model, January 1, 1990), and ‘force of infection’ which represents all factors which are not modelled explicitly but which impact on the likelihood of each population becoming infected relative to other populations. Individual population prevalence estimates are calibrated to prevalence survey data relating to each population, and secondarily to match existing country estimates including new HIV infections and HIV-related deaths from Spectrum modelling to provide consistency with an agreed baseline.

### Availability

The Optima HIV model is available free of charge via https://optimamodel.com/hiv/.

## S4. Description of the EMOD HIV Model

### Introduction

EMOD-HIV is an individual-based stochastic simulation model of sexual and vertical HIV transmission that can be calibrated to represent different settings. The model integrates population demography, HIV disease progression, and network-based HIV transmission configured to match age– and sex-specific propensities to form different sexual partnership types. Interventions such as antiretroviral therapy (ART), voluntary medical male circumcision (VMMC), and PrEP include different modes of health-seeking and outreach, can be targeted to sub-populations, and can be customized to vary over time.

### Model structure

EMOD tracks simulated individuals (“agents”) over time, following each agent from their entry into the model (birth) through ageing until they die from non-disease-related causes. To simulate the natural course of HIV infection, HIV positive agents transition through acute, latent, and advanced stages of infection based on CD4 cell count decline. HIV positive agents interact with the healthcare system, which includes voluntary counselling and HIV testing, linkage to care, retention, loss-to-follow-up, and treatment drop-out (https://emod.idmod.org/emodpy-hiv/emod/hiv-model-healthcare-systems/). For more information on the model framework, visit https://emod.idmod.org/emodpy-hiv/emod/hiv-model-overview/

### Data inputs

The synthetic population of agents in each country-specific EMOD-HIV model are calibrated using population distribution, fertility, and mortality by age from the UN World Population Prospect. HIV epidemiological data are drawn from national representative epidemiological surveys such as DHS and PHIA. The contact network is governed by parameters that include the age of sexual debut, the distribution of relationship durations, rates of partner formation, coital frequencies, and baseline condom usage probabilities. We model interventions based on country-specific historical data from existing programs, including historical volume and coverage of HIV testing, antiretroviral therapy (ART) initiation, and voluntary medical male circumcision (VMMC). For a full description of the parameters and data required to seed the model, visit https://emod.idmod.org/emodpy-hiv/emod/parameter-overview/

### Model calibration

For each country modelled, EMOD is calibrated using real-world historical data. Calibration data include time-series data on HIV prevalence, age-specific incidence, ART coverage (or number of people on ART), and population distribution by age. Parameters that cannot be directly measured are adjusted during calibration, and these include sexual network characteristics parameters, including concurrent relationships, new relationship formation rates, and assortativity by risk group. Model calibration uses a rapidly converging optimisation algorithm, Parallel Simultaneous Perturbation Optimisation, to identify parameter values that maximise the likelihood of reproducing observed data. Log-likelihood functions are used to assess the agreement between simulated trajectories and historical data across all four countries, with the calibrated model providing an acceptable fit within the specified confidence intervals. Simulation results were averaged across 250 model runs generated using parameter sets sampled from the final calibrated parameter distributions.

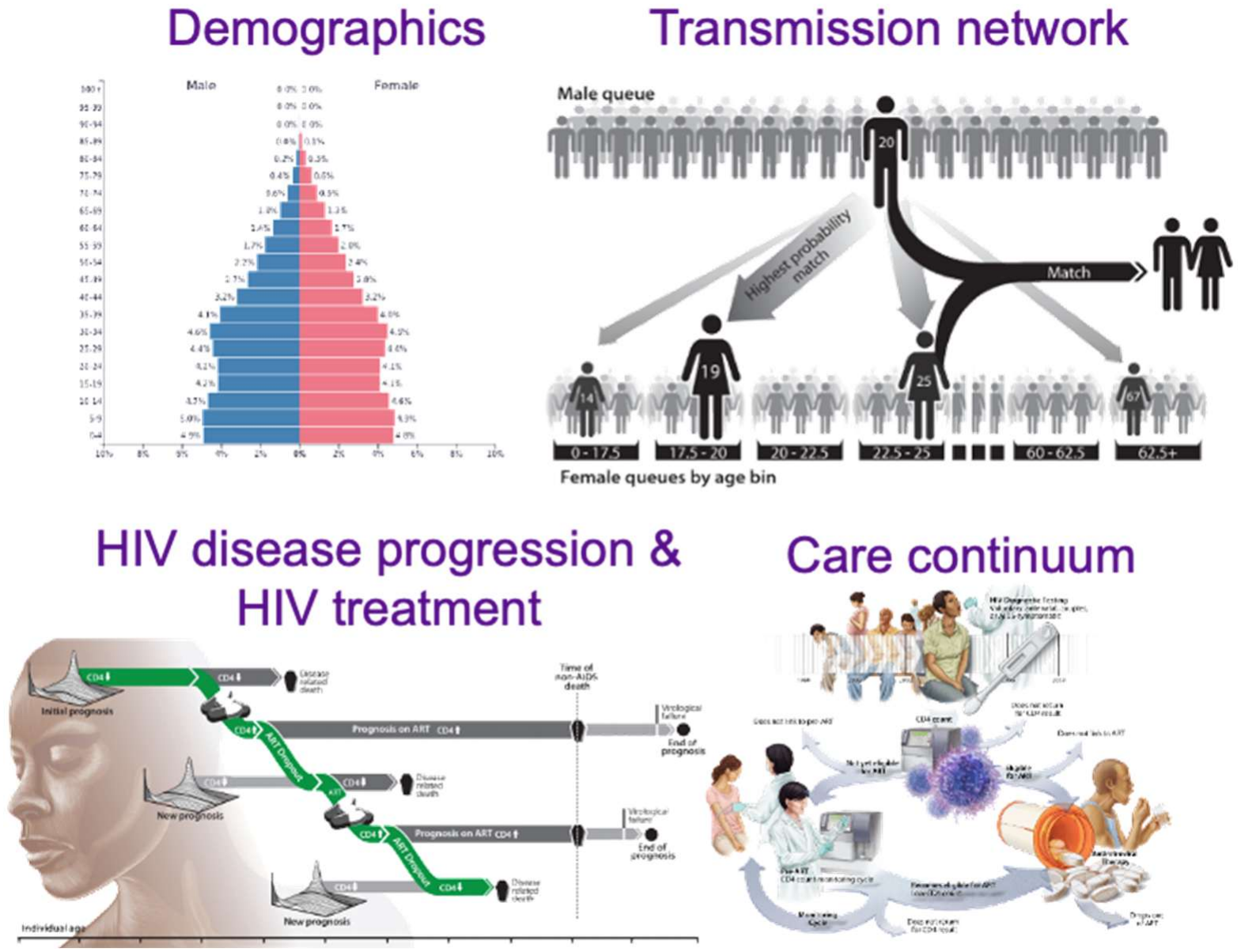

### Availability

The EMOD HIV model is available free of charge from https://github.com/InstituteforDiseaseModeling/EMOD/.

## S5. Description of the HIV Synthesis Model

### Introduction

HIV Synthesis is an individual-based simulation model that has been widely used to study policy questions related to HIV prevention and care interventions.[1–3]

### Model structure

HIV Synthesis is an individual-based stochastic model including sexual behaviour, HIV transmission, HIV progression, HIV prevention interventions and effects of ART within a sub-Saharan African context (e.g. a country, district, town, or other small area). For each simulated person in the data set, variables such as age and condomless sex, HIV testing, and, if infected with HIV, on HIV diagnosis, CD4 count, viral load, use of specific ART drugs, adherence and resistance, are updated at 3-monthly intervals. Each model run generates a simulated population of adults (ie, aged ≥15 years; children are not included in the model) from 1989, with outcomes assessed and compared from the present onwards under different assumptions about HIV prevention, treatment or care. The full model description has been published elsewhere, for example at: <u>1-s2.0-S2214109X26000884-mmc1.pdf</u>.

### Data inputs

Country-specific data are sourced from national estimates; individual-level data are gathered from peer-reviewed studies. For some parameters, where data is not available, the model samples across a wide distribution of putative values informed, where possible, by expert opinion.

### Model calibration

HIV prevalence and incidence trends, and outcomes reflecting sexual behaviour and the HIV care cascade, are compared visually to published data. We do not use a statistical fitting algorithm.

### Availability

The HIV Synthesis model is available free of charge from: https://github-pages.ucl.ac.uk/hiv-synthesis/.

## S6. Description of the PopART-IBM Model

### Introduction

PopART-IBM is a discrete-time stochastic, individual-based model written in C that simulates an HIV epidemic from 1960 to 2073 in a large, high-prevalence community in under a minute of computing time. The model was developed as part of the HPTN 071 (PopART) trial in Zambia and South Africa, and has also been applied in Rakai, Uganda and Manicaland, Zimbabwe.

The model is initialised in 1900, to give the population age distribution and sexual network time to stabilise. HIV is introduced in the population in 1960. The model uses a timestep of 1/48 year.

### Model structure

PopART-IBM models a growing general population (including births and deaths) in which each simulated individual has the following characteristics:

- A unique identifier
- Date of birth (used to calculate age at current simulation time)
- Sex (male/female)
- Sexual risk group (low/medium/high) – affecting their rate of acquiring new sexual partners, duration of sexual partnership and condom use
- HIV status (negative, acute infection, followed by chronic infection divided by CD4 cell count >500, 350-500, 200-350, <200, with progression as described in Pickles et al. PLoS Comp Bio 2021)
- Set-point viral load if living with HIV (this influences transmission and HIV disease progression as described in Cori et al. AIDS 2015)
- PrEP use (oral PrEP or long-acting Cabotegravir, depending on the modelled scenario)
- VMMV status if male (uncircumcised/circumcised, affecting susceptibility to HIV acquisition).
- HIV care cascade status if living with HIV (undiagnosed; in care but not on ART; early ART phase; on ART and virally suppressed; on ART and virally unsuppressed; out of care)
- HSV-2 status (negative, acute HSV-2, asymptomatic, symptomatic recurrence)
- A list of the unique identifiers of their current sexual partners (this can be empty if they have no partners)

Individuals aged 14+ can form casual and long-term heterosexual partnership according to rules which govern the rate at which they can acquire new partners, the age of partners number of partners an individual has at any time, and the duration of a partnership once formed. These rules for partnership formation are parameterised from the Manicaland Cohort survey data described below, including age mixing, with balancing occurring dynamically in the model to account for the fact that men report more sexual partners than women do in the survey.

Each partnership when formed has a set of characteristics:

- The type of partnership (casual or long-term)
- When the partnership will end (if ever)
- Whether the partnership is currently HIV serodiscordant or not
- Whether the partnership is currently HSV-serodiscordant or not
- Whether condoms are used consistently in the partnership or not

HIV (and similarly HSV-2) transmission only occurs in serodiscordant partnerships or through mother-to-child transmission. Transmission in a serodiscordant partnership depends on the prevention and treatment status of the partners, HIV stage of infection and set-point viral load.

### Data inputs

Demographic data (per-capita fertility and mortality rates and sex ratio) comes from UN Population Division World Population prospects 2019. Data for sexual behaviour parameters comes from the Manicaland Cohort, a series of general population surveys carried out from 1998-2021 in Manicaland Province, Zimbabwe (see Pickles et al. Lancet Global Health 2023 for details).

Mother-to-child transmission is not modelled dynamically, but utilises the mother-to-child transmission probability, probability of survival beyond the first year, and proportion of children on ART from the SPECTRUM AIDS Impact Model (AIM) projections for Manicaland from 1970-2025, assuming in the status quo scenario that this probability remains constant after 2025 (as described in Pickles et al. Lancet Global Health 2023).

The model uses the annual HIV care cascade model outputs by age and sex (0-14M/F, 15-24M/F, 25-49M/F, 50+M/F) over the period 1990-2073 generated by the Optima model for this study as inputs, with PopART-IBM calculating the number of HIV tests, ART initiations and viral suppressions required each timestep to match the proportions in each age/sex group to the nearest simulated individual in PopART-IBM.

### Model calibration

The model is calibrated to Zimbabwe DHS surveys on HIV prevalence for 2005, 2010, 2015, 2020, as well as ZimPHIA data on HIV incidence in 15-49 year olds in 2016 and 2020 and viral suppression in 15-49 year olds in 2020. The calibration process was two-staged, with initially 50,000 parameter combinations being sampled using Latin hypercube sampling; each combination was run, and target-fitting was then used to identify runs that were consistent with all the calibration data., resulting in 77 runs. In this study the median results across the 77 runs are presented.

### Availability

The PopART-IBM model is available free of charge from: https://doi.org/10.5281/zenodo.7258438

## S7. Description of the Thanzi La Onse Model

### Introduction

The Thanzi La Onse (TLO) model is an open-source, individual-based stochastic simulation of population health and the public-sector health system in Malawi. It represents demographic processes, multiple infectious and non-communicable diseases, care-seeking, clinical pathways, preventive interventions, and the resources required to deliver health services. Individuals are represented explicitly and retain demographic, socioeconomic, behavioural and clinical attributes over time. Disease processes and health-system interactions therefore occur within the same simulated population, allowing multimorbidity, competing risks, interactions between disease programmes, and health-system constraints to influence outcomes jointly [1,2].

TLO does not represent HIV as an isolated disease model. HIV transmission, natural history, prevention, diagnosis and treatment are embedded within a whole-health-system simulation. HIV-related outcomes can consequently be modified by interactions with tuberculosis (TB), malaria, pregnancy, other conditions and limitations in service delivery. The sections below summarise the model components most relevant to HIV and to comparison with other HIV models.

### Model structure

TLO is implemented in Python as a modular, event-driven simulation. Each demographic, behavioural, disease and health-service module schedules events on a central event queue. Events are executed chronologically and modify a shared individual-level state. Health-care delivery is represented using specialised health-system interaction events, which are conditional on the availability of relevant facility capacity, health-worker time, diagnostics, medicines and other consumables.

The model is initialised with a representative Malawian population and reproduces births, ageing, deaths and internal movement between urban and rural residence. Individual characteristics include age, sex, district, wealth, education and selected behavioural risk factors. Modelled health services are linked to facility levels, consumables and equipment, and health-worker cadres, allowing intervention effects to depend on both biological efficacy and the capacity of the health system to deliver.

### HIV transmission model

#### Adult horizontal transmission

New HIV infections among individuals aged 15 years and older are generated annually using a stochastic binomial process [3]. The probability of acquisition depends on a calibrated transmission parameter, the prevalence of HIV in the opposite sex among individuals who remain infectious, and individual-level relative-risk modifiers. Transmission from men to women and women to men is calculated separately. Adults who are virally suppressed on antiretroviral therapy (ART) are assumed not to transmit HIV.

Individual susceptibility is modified by sex, age, urban or rural residence, wealth, education, circumcision status, current pre-exposure prophylaxis (PrEP), previous exposure to behaviour-change counselling and female sex work. The model assumes random heterosexual mixing; same-sex transmission and injecting-drug-use transmission are not explicitly represented. Female sex workers (FSW) are represented as a distinct high-risk group, with their relative acquisition risk calibrated to empirical HIV prevalence among FSW in Malawi [4].

#### Mother-to-child transmission

HIV acquisition below age 15 years occurs through mother-to-child transmission (MTCT). Risk is partitioned into infection during pregnancy or delivery and infection during breastfeeding [5]. Maternal infection acquired during pregnancy is assigned a higher peripartum transmission probability than infection present before pregnancy. If infection does not occur during pregnancy or delivery, transmission during breastfeeding is represented as a time-to-event process.

If the mother is receiving ART and is virally suppressed, vertical transmission is assumed to be eliminated. Infants born to mothers receiving ART without viral suppression remain at risk equivalent to infants of untreated mothers. Where indicated and available, infants receive zidovudine or nevirapine prophylaxis during breastfeeding. Infants born to mothers with diagnosed HIV are also offered early infant diagnostic testing within the first months of life.

### HIV natural history and mortality

#### Adults

For untreated adults, and for adults receiving ART without viral suppression, survival from HIV infection is modelled using a two-parameter Weibull distribution with shape parameter 2.55 and an age-dependent scale parameter. This produces, for example, a median untreated survival of approximately 10.6 years for men infected at ages 25-34 years, based on pre-ART survival data from low– and middle-income settings [6]. AIDS onset is scheduled before HIV-related death; time from AIDS onset to death is sampled from an exponential distribution with a mean of 18 months. Sustained viral suppression on ART prevents AIDS onset and AIDS-related death while suppression is maintained.

#### Children

Paediatric progression depends on the timing of infection. For children infected before age 5 years, survival is modelled differently for infection acquired before or during birth versus infection acquired postnatally. Infection occurring before or during birth is associated with very rapid progression (median survival approximately 0.64 years), whereas postnatal infection follows a Weibull survival distribution with substantially longer survival (median approximately 16 years) [7]. ART with viral suppression prevents progression to AIDS and AIDS-related death while suppression persists.

### HIV diagnosis, treatment and monitoring pathways

#### HIV testing and diagnosis

HIV testing is represented through multiple entry routes: voluntary testing, symptom-prompted care-seeking, routine testing within other health-service contacts (including antenatal and TB-related care), and early infant diagnosis. Testing volumes and age-specific referral patterns are calibrated to programme data. From 2023, HIV self-testing is represented through community-based services; individuals with a positive self-test are referred to a health facility for confirmatory testing according to the national testing pathway.

A negative HIV test can initiate prevention pathways, including PrEP, voluntary medical male circumcision (VMMC) and counselling. A confirmed positive result initiates linkage to HIV care and eligibility for ART. The consequences of testing are therefore represented through downstream changes in treatment initiation, viral suppression, onward transmission and access to preventive services.

### ART initiation, retention and viral suppression

ART initiation and continuation are represented explicitly. Following initiation, the first dispensing/follow-up event occurs after 30 days; subsequent ART appointments occur at three– or six-month intervals according to programme assumptions. Retention is parameterised to observed programme performance. If ART is available, the probability of viral suppression is age– and sex-specific and is informed by Malawi programme data. Viral suppression is defined as HIV RNA <200 copies/mL for the purpose of infectiousness in the transmission model.

Treatment interruption can arise through behavioural processes or health-system constraints. Where ART or other required consumables are unavailable, repeat visits or referrals can occur; in the model specification, most individuals return for a repeat appointment after a stock-out, while a minority are lost to follow-up and return later. Consequently, treatment outcomes reflect both clinical parameters and service-delivery performance.

### Viral-load monitoring and adherence support

Viral-load monitoring is linked to ART follow-up and provides a mechanism for identifying incomplete treatment response. In the standard pathway, routine viral-load testing is scheduled every two years. An unsuppressed result triggers referral for adherence counselling after a delay reflecting laboratory result return and clinical action. Modelled suppression probabilities are adjusted to reflect the beneficial effect of viral-load monitoring followed by clinical action. This mechanism is distinct from the biological efficacy of ART: removing monitoring reduces the identification and management of incomplete response rather than changing ART efficacy itself.

**Figure 1.**
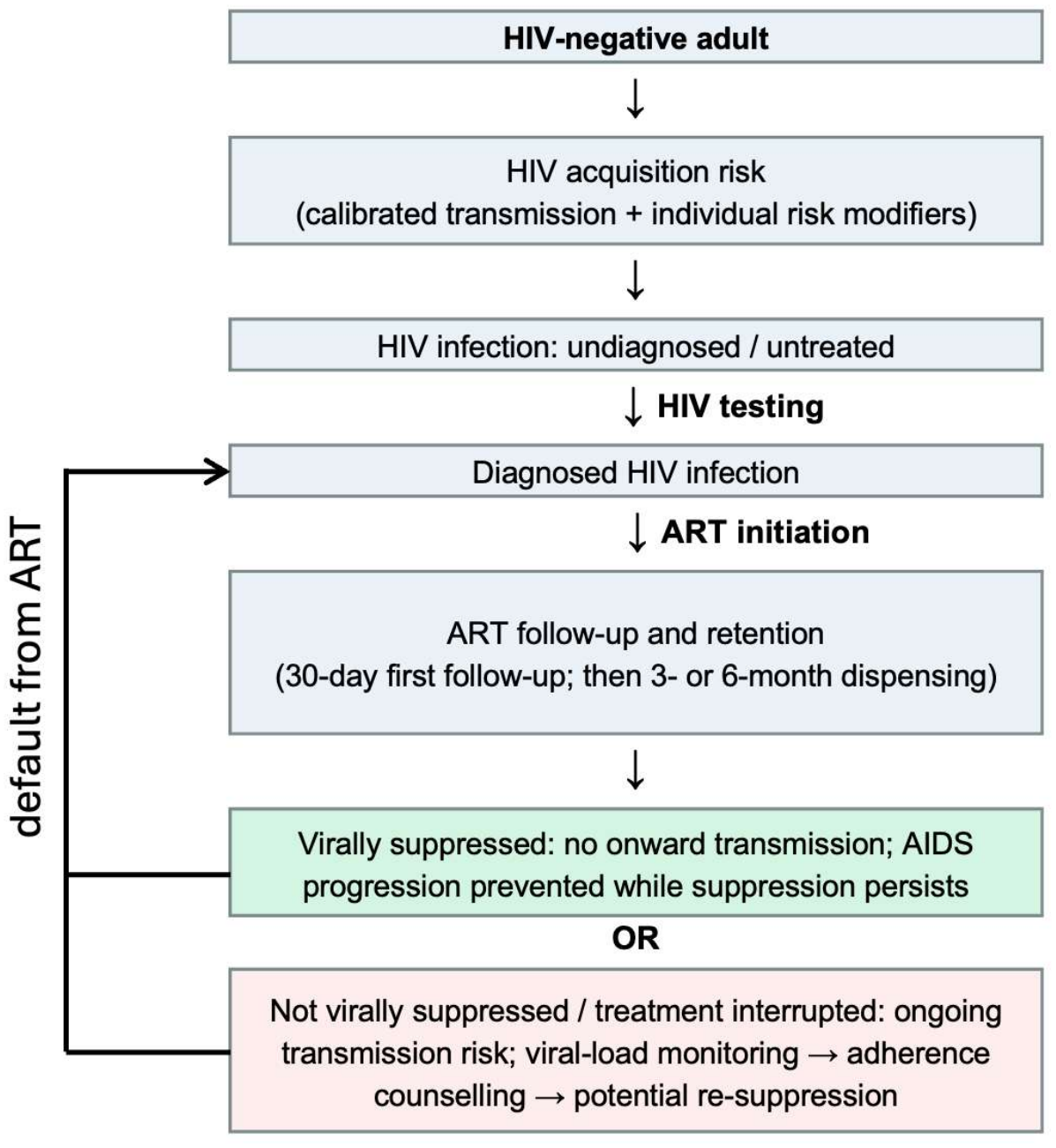
Adult HIV natural history and care pathway.

### PMTCT and paediatric HIV pathway

Pregnancy and HIV care are linked through routine antenatal services. Antenatal care includes HIV testing, and diagnosed maternal HIV status determines ART and infant pathways. Maternal viral suppression is the principal determinant of MTCT in the model: no vertical transmission is assumed when the mother is on ART and virally suppressed, whereas untreated or non-suppressed maternal infection permits peripartum and breastfeeding transmission. Infants born to mothers with diagnosed HIV enter early infant diagnosis and prophylaxis pathways. Paediatric HIV infection then follows age– and timing-specific natural history unless ART is initiated and viral suppression achieved [5, 7].

**Figure 2.**
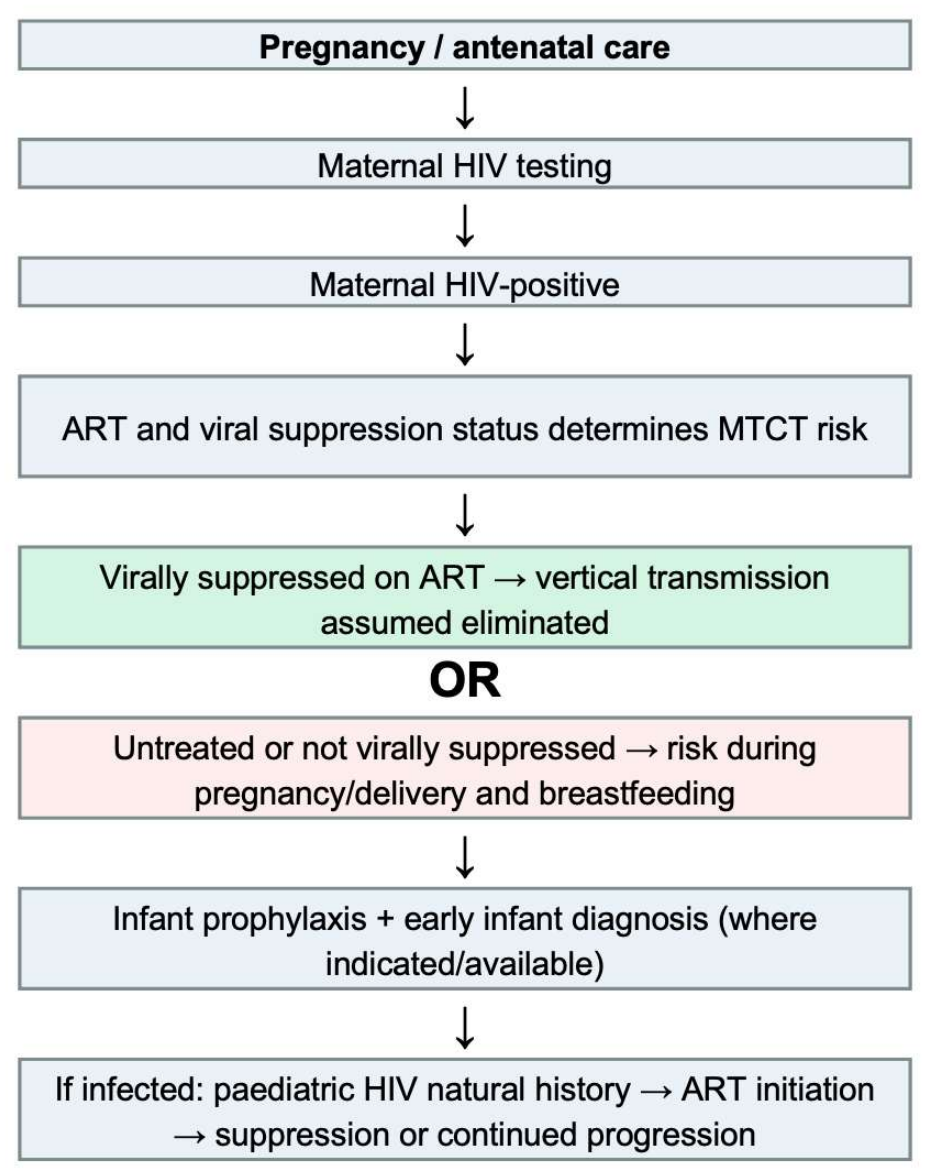
PMTCT and paediatric HIV pathway.

### HIV prevention and HIV-specific interventions represented

The HIV module contains prevention, diagnosis, treatment and monitoring interventions that can be modified independently or jointly in scenario analyses (Table 1).

**Table 10.** HIV-related interventions.

| **Intervention / component** | **Population / trigger** | **Model representation** | **Key delivery feature** |
|---|---|---|---|
| Facility-based HIV testing | Adults/children according to testing route | Voluntary, symptom-prompted and routine testing; linked to downstream prevention or treatment pathways | Requires appointment time and test consumables |
| HIV self-testing | Community-based testing from 2023 | Positive self-test followed by referral for confirmatory facility testing | Can be modified separately from facility testing |
| ART | Diagnosed PLHIV | Explicit initiation, dispensing, retention, viral suppression and interruption | First follow-up after 30 days; thereafter 3- or 6-month dispensing |
| Viral-load monitoring | People receiving ART | Detects non-suppression and triggers adherence counselling | Standard pathway modelled at two-yearly intervals in recent analyses |
| Cotrimoxazole | PLHIV receiving HIV care | Delivered with ART where indicated/available; also affects malaria risk | Cross-disease benefit represented |
| TPT/IPT | PLHIV and other eligible groups | TB preventive therapy integrated with HIV service delivery | Reduces active TB risk; affects HIV outcomes through HIV-TB interaction |
| Oral PrEP | FSW; high-risk AGYW in specified programme periods | Reduces HIV acquisition risk during current use; three-month dispensing cycles | Continuation/cessation reassessed at follow-up |
| Long-acting injectable PrEP (CAB-LA) | Eligible PrEP users from 2025 in recent scenarios | Higher protective efficacy and two-month duration | Changes visit frequency and health-system demand |
| VMMC | HIV-negative males after negative test | Reduces male heterosexual acquisition risk | Consumes staff time and commodities; coverage calibrated to Malawi data |
| PMTCT / infant prophylaxis | Pregnant women with HIV and HIV-exposed infants | Maternal ART/suppression modifies MTCT; infant prophylaxis and early diagnosis represented | Linked to antenatal and infant-care contacts |
| Behaviour-change counselling | Eligible individuals according to programme pathway | Reduces acquisition risk through individual risk modifier | Risk reduction persists according to model assumptions |

### Integration with TB and other health services

HIV and TB are explicitly linked. Untreated or non-suppressed HIV increases the risk of active TB; active TB in a person with HIV triggers AIDS onset in the model. HIV status also affects TB diagnostic pathways. Individuals diagnosed with HIV are routinely referred for TB symptom screening, while HIV testing is offered during TB treatment. ART dispensing can include TPT and cotrimoxazole where indicated and available. These links allow interventions delivered through one programme to alter outcomes attributed to another disease.

HIV also interacts with malaria and other conditions represented in TLO. Untreated or non-suppressed HIV increases the risk of clinical and severe malaria, and cotrimoxazole delivered through HIV care reduces malaria risk. Because individuals remain within a common population and health system, disease-specific programmes can therefore generate indirect health effects through survival, co-morbidity and competition for health-system resources.

**Figure 3.**
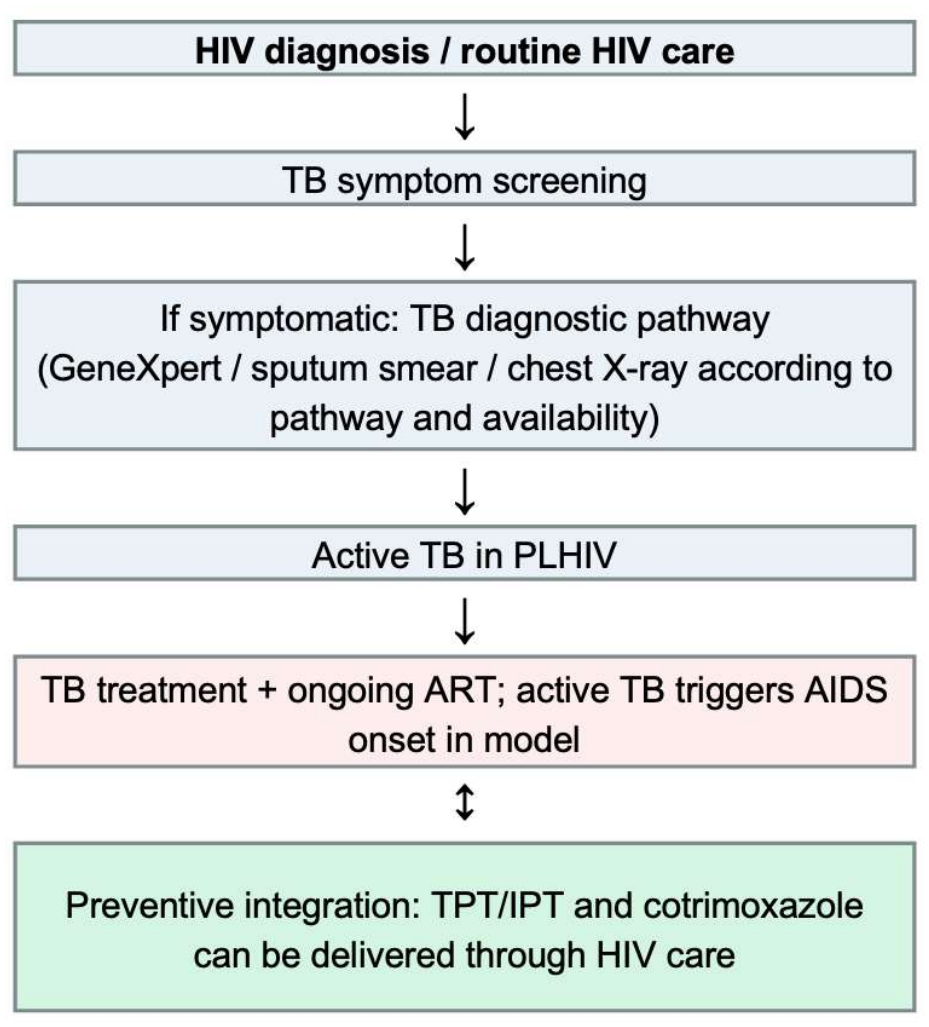
Integrated HIV-TB service pathway.

### Health-system constraints and service delivery

A defining feature of TLO is that effective coverage emerges from the interaction between demand for care and available health-system resources. HIV testing, ART, viral-load monitoring, PrEP, VMMC, infant prophylaxis, TB diagnostics and preventive therapies require specific appointments, cadres and consumables. When required resources are unavailable, the model can schedule repeat attendance, referral to another facility, delayed care or loss to follow-up, according to the service pathway. The same appointment can contain multiple services where consistent with Malawi treatment guidelines. Health-worker time is assigned by appointment type and facility level, allowing programme scale-up or simplification to change congestion and thereby indirectly affect other services [1,8].

### Data inputs and calibration

The TLO model is parameterised using Malawi-specific data. Demographic and socioeconomic characteristics are informed by national census and household-survey data, including Malawi Demographic and Health Surveys and population projections. HIV-specific inputs include survey and programme data describing HIV prevalence, testing, ART coverage, viral suppression, circumcision and prevention-service uptake, supplemented by published epidemiological evidence where Malawi-specific estimates are unavailable [1,9,10]. Health-system inputs include facility structure, workforce availability, appointment time requirements, consumable availability and routine service volumes.

Disease outputs are calibrated or validated against multiple empirical data sources. HIV calibration includes comparison of model outputs with observed prevalence and programme indicators and, where appropriate, estimates from established external models. For FSW, the relative acquisition risk is calibrated to empirical prevalence data [4]. Published TLO applications also compare modelled disease and health-system outputs with Malawi programme data and independent international sources. Calibration uncertainty and stochastic variability are propagated through repeated simulations, and results are generally reported as means with 95% uncertainty intervals.

### Availability

The Thanzi La Onse model is open source and available free of charge from https://www.tlomodel.org/. Model documentation, parameter sources and links to source-code releases are available through the project website and associated repositories.

## S8. Model Interventions

| **Modeling team** | **PrEP** | **VMMC** | **Condom promotion and/or availability** | **Key population outreach** | **Testing** | **Adherence support** |
|---|---|---|---|---|---|---|
| **Goals** | Provided to FSW, AGYW, MSM by method mix (oral only; choice of oral or injectable); acts directly on incidence. Lenacapavir used for PrEP mix scenario. | Men ages 15-49, through changes in coverage. Acts directly on incidence in men. | Condom promotion decreases condom non-use. A 1 percentage point increase in coverage of condom promotion reduces condom non-use 0.76% in high-risk, 0.19% in medium-risk, and 0.24% in low-risk populations.<br>Based on analysis of condom volumes by donor or funder done for this project, we had a specified input % reduction in condom use for each country for the base scenario. We applied this same % reduction in condom use to each sexually active population in Goals (people in stable couples, people with non-regular partners, FSW/clients, MSM, and PWID). Instead of modeling a "condom provision" intervention, this just assumes that if condom availability fell by X%, then condom use would fall by X%. | Represented through increased condom use in MSM and FSW | Indirectly modelled using changes in population ART coverage from Optima testing scenarios. | Not included |
| **HIV Synthesis** | Provided to FSW, AGYW, and MSM by method mix (oral only; choice of oral or injectable); effectiveness depends on adherence. Lenacapavir used for PrEP mix scenario. | Modifies risk of acquisition in men given an exposure from woman with HIV. | Only condomless partnerships (long-term and short-term) are modelled in HIV Synthesis so condom provision is not explicitly modelled. We approximated a decrease in condom use for the baseline scenario by (i) increasing the number of short-term condomless partners among a proportion of higher risk individuals, and (ii) increasing the propensity for all individuals to maintain long-term condomless partnerships. | Reduced HIV acquisition in MSM, reduced condomless sex partners in FSW. | Although testing is modelled explicitly in HIV Synthesis, testing rates were unchanged between the status quo and the base scenarios in order to align the base treatment cascade with other models. Testing was therefore not able to be evaluated as an intervention. | Adherence and retention support for adults aged 15+ |
| **PopART-IBM** | Provided to AGYW by method mix (oral only; choice of oral or injectable); acts directly on incidence. Cabotegravir is used for PrEP mix scenario. | Men ages 15-49, through changes in uptake. Acts directly on incidence in men. | Condom use is modelled at the partnership level, with each partnership either using condoms consistently or not using them. When a new partnership is formed, a random draw is made to determine if condoms will/will not be consistently used, with the probability determined by whether the partnership will be long-term or casual.<br>Defunding of generalized condom programmes results in a change in the probability of consistent condom use in new partnerships. This change is calculated as follows: we assume that existing programmes reduce condom non-use in long-term partnerships by 17% and in casual partneships by 55%. If p is the probability of condoms being used for a given type of partnership with the existing programmes, and f is the decrease in non-use due in that type of partnership to existing programmes, the new probability is (1-(1-p)/(1-f)), or 0, whichever is higher. Furthermore, at the time of defunding, condom use among existing partnerships is instantaneously proportionately by the same reduction factors so that condom use is approximately stable thereafter. | Modelled as annual rates of treatment initiation by age group (15-24, 25-49, 50+) and sex. These rates are adjusted annually so that the proportion of PLHIV aware of status who are on ART (by age group and sex) matches the proportion reported by the Optima HIV model in that year for the same scenario. | Modelled as annual testing rates by age group (15-24, 25-49, 50+) and sex. These rates are adjusted annually so that the proportion of PLHIV aware of status (by age group and sex) matches the proportion reported by the Optima HIV model in that year for the same scenario. |  |
| **Optima HIV** | PrEP programmes disaggregated by method mix (oral, injectable, dapavirine ring) and population reached (FSW, AGYW, MSM, PWID, men at high risk) as relevant to each country. PrEP person-coverage adjusted to proportion of exposure events covered by ARV-based pre-exposure prophylaxis according to the type of coverage data available, PrEP modality, average continuation, adherence, and relative risk of those on PrEP compared to those not on PrEP. In these analysis injectable PrEP was based on the estimated cost and effectiveness of Cabotegravir. | Men ages 15-49, disaggregated through traditional versus medical circumcision. Reduces probability of HIV transmission by 58%. | Condom use is modelled at the partnership level. Partnerships are divided into regular, casual, and commercial, and for each pair of age- and risk-based populations in each country. Condoms interventions are disaggregated differently by country and may contain multiple different modalities (e.g. as condom distribution including procurement cost only, as integrated social and behavior change communication including educational and distribution components, or within vertically integrated programs where a key population might receive condoms, education, and HIV testing as part of a package). The modelled "condoms" programs in Optima HIV for this analysis reflect condoms programs reaching non-key populations and exclude the impact of focused key population condom distribution, which are covered under respective key population services where modelled. Partnerships between key and non-key populations may be influenced by both programs.<br>Defunding of condoms programs results in reduced condom use for casual and commercial partnerships, reflecting the proportion of condom use that could be attributed to specific condoms or SBCC interventions. In South Africa and Malawi reduced condom use for regular partnerships was also attributed to condoms interventions. The effect size differs by each partnership type for each pair of populations in each country depending on the modelled condoms package in each country relative to the estimated number of casual and commercial partnerships for each population, and based on available historical and most recently reported behavioural data for condom use reconciled with the coverage of the condoms programs. | Prevention and testing services tailored to key populations (FSW, MSM, PWID, people in prison) incorporate condom-based prevention (excluding PrEP) and/or testing services, dependent on local programme structure and data availability. Accordingly, these interventions are modelled to increase condom use in casual/commercial partnerships and/or increase testing and diagnosis among people with undiagnosed HIV. | Testing modalities vary by country, including facility-based testing, antenatal screening, community-based testing, and self-testing. Key population focused testing services are considered under key population outreach. | The category of adherence programs implemented in different settings (Kenya, South Africa, and Zimbabwe) includes treatment support interventions that change the modelled rates for linkage to care, loss to follow-up, resumption of treatment after loss to follow-up, or treatment failure (loss of viral suppression). Different modalities are implemented that reach specific populations e.g. adolescents or adults, and that target specific aspects of the care cascade. |
| **Thanzi la Onse** | PrEP is currently offered to FSW and AGYW. Coverage can be scaled by changing referral, uptake and continuation probabilities. The model can represent a mix of oral and long-acting injectable PrEP, with product-specific assumptions on effectiveness and duration of protection. While on PrEP, individuals have a reduced probability of HIV acquisition. Outputs include PrEP coverage, person-years on PrEP, infections averted and programme resource use. | Circumcision in males <15 years accounts for approx 40% of VMMC in Malawi according to UNAIDS & WHO/DHIS2 2015-2019. We have two rates, one for males <15 and one for males >15 years. The rate increases after 2019 due to rapid scale up. If <15 yrs, annual probability of VMMC applied. If >15 yrs, person is referred following negative HIV test. | Condom use is not explicitly modelled as a standalone intervention within the Thanzi la Onse framework. Instead, its effects are implicitly captured through calibration of transmission dynamics to observed HIV incidence and prevalence. These calibrated parameters reflect the combined effect of multiple behavioural and biomedical factors, including background levels of condom use and sexual behaviour patterns. | Not included | We include testing through ANC, testing following onset of symptoms, provider-initiated testing and random (spontaneous testing). | Adherence support is modelled as a referral to counselling following a viral load test indicating unsuppressed viral load. This counselling acts to increase the probability of viral suppression in that individual. |
| **EMOD** | Can be provided to FSW, AGYW, clients of FSWs, and the general population. Any PrEP - injectable (Cab or Len), Dapvirine ring or oral can be modelled, with predefined PrEP effectiveness. Cab costs used for this exercise. | All males are categorized based on traditional or medical circumcision, which reduces the probability of HIV transmission by 60%. | Condom use is probabilistically assigned and can be configured based on demographic factors, partnership types, and intervention strategies. | Key population considered in EMOD - FSW and their clients, AGYW. Prevention and testing interventions can be modelled and evaluated if there is evidence for efficacy, costing and coverage. | Testing modalities vary by country, but all countries included testing through ANC and symptomatic testing, as well as routine (once every two years) clinical testing. | Not included in Kenya and Malawi model. Adherence support for 15+ in South Africa and Zimbabwe model |

## S9. Unit Costs

| **Program** | **Cote d'Ivoire** | **Kenya** | **Uganda** | **Malawi** | **Zimbabwe** | **Mozambique** | **Eswatini** | **South Africa** | **Unit** |
|---|---|---|---|---|---|---|---|---|---|
| HIV testing - facility-based | 22.55 | 25.11 | 13.76 | 13.03 | 19.68 | 19.68 | 19.68 | 25.61 | Per person tested |
| HIV testing - contact tracing | 27.52 | 27.52 | 27.52 | 27.52 | 27.52 | 27.52 | 27.52 | 27.52 | Per person tested |
| HIV testing - self tests | 12.75 | 12.75 | 12.75 | 12.75 | 12.75 | 12.75 | 12.75 | 12.75 | Per person tested |
| ART | 121.37 | 112.55 | 101.89 | 100.1 | 111.92 | 100.18 | 126.82 | 207.01 | Per person-year |
| PMTCT | 22.55 | 25.11 | 13.76 | 13.03 | 19.68 | 19.68 | 19.68 | 25.61 | Per person tested |
| Condoms | 0.027 | 0.027 | 0.027 | 0.027 | 0.027 | 0.027 | 0.027 | 0.059 | Per condom |
| PrEP - oral (daily) | 84.36 | 89.76 | 81.96 | 76.15 | 76.88 | 75.31 | 101.02 | 114.29 | Per person-year |
| PrEP - injectable (CAB-LA) | 93.4 | 93.61 | 91.93 | 88.36 | 89.89 | 87.85 | 103.64 | 111.79 | Per person-year |
| PrEP - injectable (LEN) | 75.89 | 76.03 | 74.93 | 72.59 | 73.6 | 72.25 | 82.6 | 87.94 | Per person-year |
| VMMC | N/A | 53.73 | 29.6 | 32.08 | 60.24 | 67.98 | 101.93 | 145.59 | Per male circumcised |
| FSW outreach services | 33.45 | 242.76 | 9.48 | 279 | 132 | 41.59 | 112.5 | 57.58 | Per person reached |
| MSM outreach services | 37.1 | 152.35 | 9.48 | 61.44 | 234 | 176.35 | 134.03 | 132.8 | Per person reached |
| ART Adherence support |  | 31 |  | 11.32 | 7.89 |  |  |  |  |

**VMMC:**
1. Averaged the public sector costs for each country from S6 Annex from Bautista-Arredondo S, et al., 2021. (Available at: https://doi.org/10.1371/journal.pone.0249076)
2. Converted unit costs from 2016 USD to local currency using: https://fiscal.treasury.gov/resources/reports-statements
3. Calculated GDP Deflator ration for 2023 to 2016 for each country using data from World Development Indicators (Last Updated: 06/28/2024)
4. Applied GDP Deflator to 2016 local currency unit cost to inflate to 2023 costs in local currency.
5. Converted back into USD using: https://fiscaldata.treasury.gov/datasets/treasury-reporting-rates-exchange/treasury-reporting-rates-of-exchange
**PrEP:**
Costs are provided per person for a full year of product use or by initiation or refill visit, to allow for use in different types of models. Goals used the per person full year
costs (product plus service delivery) as the unit cost; some simulation models incorporated the initiation and refill visit costs separately.
PrEP product costs:
Oral PrEP: USAID Global Health Supply Chain Program catalogue 2023, USD \$3.90 per month + 22% for procurement/freight and handling costs
Ring PrEP:
one month ring from USAID GLOBAL HEALTH SUPPLY CHAIN PROGRAM catalogue + 22% for procurement/freight and handling costs
3-month ring: cost estimate from USAID + 22% for procurement/freight and handling costs
CAB PrEP: Viiv non-profit cost for 2024: 23.50 GBP = est \$28.58 USD + est cost for syringe and 2 needles from USAID Global Health Supply Chain Program
catalogue 2023 + 22% for procurement/freight and handling
Service delivery costs by method and country: PrEP-it (https://www.prepitweb.org/)
Oral PrEP: these costs are based on an analysis of results from 6 facility-based costing studies, with labor costs derived from country-specific salary data.
Available at: https://www.prepwatch.org/wp-content/uploads/2021/11/PrEP-it\_WhitePaper\_June2021.pdf
Ring PrEP: these costs are based on a single normative costing study Stegman, P et al., 2025. Available at: https://pmc.ncbi.nlm.nih.gov/articles/PMC11929272/
CAB PrEP: these costs are adapted to the PrEP-it format from the South Africa CAB PrEP costing model, developed by HE2RO.
As with the other methods, labor costs are from country-specific salary data
**Outreach:**
Cote d'Ivoire: https://documents.worldbank.org/en/publication/documents-reports/documentdetail/823091527773516950/optimizaci%c3%b3n-de-las-inversiones-para-la-respuesta-al-vih-en-per%c3%ba
Kenya: Costing HIV Prevention in Kenya "HIV Prevention costing 10th June 2023.pdf" NSDCC, NASCOP, PHDA, University of Manitoba.
Mozambique: Triangulated for WHO Last Mile (WLM)
Malawi FSW outreach:  Opuni M,  et. al. 2023. Available at: https://pmc.ncbi.nlm.nih.gov/articles/PMC10285728/
Malawi MSM outreach: 2017 Investment Case for Malawi
Eswatini: http://swaziaidsprogram.org/wp-content/uploads/2016/03/FINAL-SWAZILAND-INVESTMENT-CASE\_29-June-2014.pdf
Uganda: Uganda AIDS Commission: The HIV Investment Framework for Uganda 2021-2030: Investing Now to Save for the Future.
South Africa FSW outreach: HIV Investment Case-Full Report--v1.2
South Africa MSM outreach: M&E Framework for NASF 2017-2021

## Footnotes

1 http://hivmodeling.org/hiv-models

## References

1. UNAIDS, UNAIDS. 90-90-90: an ambitious treatment target to help end the AIDS epidemic. Geneva: Unaids. 2014; 9–23.

2. UNAIDS. Confronting inequalities: Lessons for pandemic responsesfrom 40 years of AIDS. Geneva, Switzerland: UNAIDS; 2021. Available: https://www.unaids.org/en/resources/documents/2021/2021-global-aids-update

3. The AIDS response in the 2030 agenda for sustainable development: joint work, shared gains | UNAIDS. [cited 29 Jan 2026]. Available: https://www.unaids.org/en/AIDS_SDGs

4. UNAIDS. UNAIDS Global AIDS Update 2025: AIDS, Crisis and the Power to Transform. United Nations; 2025.

5. Gray RH, Wawer MJ, Kigozi G, Serwadda D. Commentary: Disease modelling to inform policy on male circumcision for HIV prevention. Int J Epidemiol. 2008;37: 1253–1254. doi:10.1093/ije/dyn081

6. Njeuhmeli E, Forsythe S, Reed J, Opuni M, Bollinger L, Heard N, et al. Voluntary Medical Male Circumcision: Modeling the Impact and Cost of Expanding Male Circumcision for HIV Prevention in Eastern and Southern Africa. Sansom SL, editor. PLoS Med. 2011;8: e1001132. doi:10.1371/journal.pmed.1001132

7. Pretorius C, Stover J, Bollinger L, Bacaër N, Williams B. Evaluating the cost-effectiveness of pre-exposure prophylaxis (PrEP) and its impact on HIV-1 transmission in South Africa. PLoS One. 2010;5: e13646. doi:10.1371/journal.pone.0013646

8. Pretorius C, Schnure M, Dent J, Glaubius R, Mahiane G, Hamilton M, et al. Modelling impact and cost-effectiveness of oral pre-exposure prophylaxis in 13 low-resource countries. J Int AIDS Soc. 2020;23: e25451. doi:10.1002/jia2.25451

9. McLean AR, Bower SM. Imperfect vaccines and herd immunity to HIV. Proc R Soc Lond B. 1993;253: 9–13. doi:10.1098/rspb.1993.0075

10. Anderson RM, Swinton J, Garnett GP. Potential impact of low efficacy HIV-1 vaccines in populations with high rates of infection. Proc Biol Sci. 1995;261: 147–151. doi:10.1098/rspb.1995.0129

11. Tweya H, Keiser O, Haas AD, Tenthani L, Phiri S, Egger M, et al. Comparative cost-effectiveness of Option B+ for prevention of mother-to-child transmission of HIV in Malawi. AIDS. 2016;30: 953–962. doi:10.1097/QAD.0000000000001009

12. Phillips AN, Bershteyn A, Revill P, Bansi-Matharu L, Kripke K, Boily M-C, et al. Cost-effectiveness of easy-access, risk-informed oral pre-exposure prophylaxis in HIV epidemics in sub-Saharan Africa: a modelling study. The Lancet HIV. 2022;9: e353–e362. doi:10.1016/S2352-3018(22)00029-7

13. Garnett GP, Herbeck JT, Akullian A. The changing cost-effectiveness of primary HIV prevention: simple calculations of direct effects. J Int AIDS Soc. 2025;28: e26494. doi:10.1002/jia2.26494

14. Kripke K, Eakle R, Cheng A, Rana S, Torjesen K, Stover J. The case for prevention – Primary HIV prevention in the era of universal test and treat: A mathematical modeling study. eClinicalMedicine. 2022;46. doi:10.1016/j.eclinm.2022.101347

15. UNAIDS. Overcoming disruption, transforming the AIDS response. World AIDS Day report 2025. 2025. Available: https://www.unaids.org/en/UNAIDS-WAD-report-2025

16. Stover J, Glaubius R, Teng Y, Kelly S, Brown T, Hallett TB, et al. Modeling the epidemiological impact of the UNAIDS 2025 targets to end AIDS as a public health threat by 2030. PLOS Medicine. 2021;18: e1003831. doi:10.1371/journal.pmed.1003831

17. Kerr CC, Stuart RM, Gray RT, Shattock AJ, Fraser-Hurt N, Benedikt C, et al. Optima: A Model for HIV Epidemic Analysis, Program Prioritization, and Resource Optimization. JAIDS Journal of Acquired Immune Deficiency Syndromes. 2015;69: 365–376. doi:10.1097/QAI.0000000000000605

18. Bershteyn A, Gerardin J, Bridenbecker D, Lorton CW, Bloedow J, Baker RS, et al. Implementation and applications of EMOD, an individual-based multi-disease modeling platform. Pathog Dis. 2018;76: fty059. doi:10.1093/femspd/fty059

19. Cambiano V, Miners A, Lampe FC, McCormack S, Gill ON, Hart G, et al. The effect of combination prevention strategies on HIV incidence among gay and bisexual men who have sex with men in the UK: a model-based analysis. The Lancet HIV. 2023;10: e713–e722. doi:10.1016/S2352-3018(23)00204-7

20. Pickles M, Cori A, Probert WJM, Sauter R, Hinch R, Fidler S, et al. PopART-IBM, a highly efficient stochastic individual-based simulation model of generalised HIV epidemics developed in the context of the HPTN 071 (PopART) trial. PLOS Computational Biology. 2021;17: e1009301. doi:10.1371/journal.pcbi.1009301

21. Hallett TB, Mangal TD, Tamuri AU, Arinaminpathy N, Cambiano V, Chalkley M, et al. Estimates of resource use in the public-sector health-care system and the effect of strengthening health-care services in Malawi during 2015–19: a modelling study (Thanzi La Onse). The Lancet Global Health. 2025;13: e28–e37. doi:10.1016/S2214-109X(24)00413-3

22. Lyons CE, Twahirwa Rwema JO, Makofane K, Diouf D, Mfochive Njindam I, Ba I, et al. Associations between punitive policies and legal barriers to consensual same-sex sexual acts and HIV among gay men and other men who have sex with men in sub-Saharan Africa: a multicountry, respondent-driven sampling survey. The Lancet HIV. 2023;10: e186–e194. doi:10.1016/S2352-3018(22)00336-8

23. Marc Manceau, Loveleen Bansi-Matharu, Aibek Bekbolotov, Stela Bivol, Anna L Bowring, Aleny Couto, et al. Projecting HIV epidemic trajectories to 2040 under five public health investment scenarios: A multi-model comparative analysis across six countries.

24. Taramusi I, Stover J, Glaubius R, Apollo T, Ncube G, Mugurungi O, et al. HIV incidence and prevalence projections for Zimbabwe: Findings from five mathematical models. African Journal of AIDS Research. 2025;24: 44–52. doi:10.2989/16085906.2025.2518936

25. Moolla H, Phillips A, Ten Brink D, Mudimu E, Stover J, Bansi-Matharu L, et al. A quantitative assessment of the consistency of projections from five mathematical models of the HIV epidemic in South Africa: a model comparison study. BMC Public Health. 2023;23: 2119. doi:10.1186/s12889-023-16995-9

26. under review. Maintaining HIV control in an era of severe funding uncertainty: multi-model cost-effectiveness analyses of HIV treatment and prevention alternatives in eight sub-Saharan African countries.

27. Rao M, Freeman M, Thijssen J, Bland S, Sculpher M, Claxton K, et al. Insights from Financial Economics to Value Healthcare Investments that Reduce System-Level Risks: Example of Disease Elimination and Eradication. Appl Health Econ Health Policy. 2026;24: 449–458. doi:10.1007/s40258-026-01037-3

## References

1. Avenir Health. Spectrum Manual: Spectrum System of Policy Models [cited 2017 Feb. 16]. Available from: http://avenirhealth.org/Download/Spectrum/Manuals/SpectrumManualE.pdf.

2. Stover J, Mattur D, Pliakas T, Valladares R. The impact and cost of reaching the UNAIDS global HIV targets. MedRxiv. 2025. doi: 10.1101/2025.07.01.25330647.

3. Stover J, Hallett TB, Wu Z, Warren M, Gopalappa C, Pretorius C, et al. How can we get close to zero? The potential contribution of biomedical prevention and the Investment Framework towards an effective response to HIV. PLoS One. 2014;9(11):e111956. doi: 10.1371/journal.pone.0111956.

4. Stover J, Glaubius R, Teng Y, Kelly S, Brown T, Hallett TB, et al. Modeling the epidemiological impact of the UNAIDS 2025 targets to end AIDS as a public health threat by 2030. PLoS Med. 2021;18(10):e1003831. doi: 10.1371/journal.pmed.1003831.

5. Kahn JG, Bollinger LA, Stover J, Marseille E. Improving the Efficiency of the HIV/AIDS Policy Response: A Guide to Resource Allocation Modeling. In: Holmes KK, Bertozzi SM, Bloom BR, Jha P, editors. Major Infectious Diseases 3rd edition. Washington, D.C.: The International Bank for Reconstruction and Development / The World Bank; 2017.

6. United Nations Department of Economic and Social Affairs Population Division. World Population Prospects 2024: Methodology of the United Nations population estimates and projections. (UN DESA/POP/2024/DC/NO. 10), 2024.

7. Stover J, Glaubius R. Methods and assumptions for estimating key HIV indicators in the UNAIDS annual estimates process. J Acquir Immune Defic Syndr. 2024;95(1S):e5–e12. doi: 10.1097/QAI.0000000000003316.

8. Stevens O, Sabin K, Anderson R, Ll, Arias Garcia S, Willis K, Rao A, et al. Population size, HIV prevalence, and antiretroviral therapy coverage among key populations in sub-Saharan Africa: collation and synthesis of survey data, 2010-23. Lancet Glob Health. 2024;12(9):e1400–e12. doi: 10.1016/S2214-109X(24)00236-5.

9. Hodgins C, Stannah J, Kuchukhidze S, Zembe L, Eaton JW, Boily M-C, et al. Population sizes, HIV prevalence, and HIV prevention among men who paid for sex in sub-Saharan Africa (2000–2020): A metaanalysis of 87 population-based surveys. PLoS Med. 2022;19(1):e1003861. doi: 10.1371/journal.pmed.1003861.

10. Joint United Nations Programme on HIV/AIDS. AIDSInfo: UNAIDS; 2023 [July 14, 2023]. Available from: http://aidsinfo.unaids.org/.

11. Joint United Nations Programme on HIV/AIDS. Key Population Atlas: UNAIDS; 2021. Available from: https://kpatlas.unaids.org/.

12. Joint United Nations Programme on HIV/AIDS (UNAIDS). Global AIDS Update 2025 – AIDS, Crisis, and the Power to Transform. Geneva: UNAIDS; 2025.

13. Nelder JA, Mead R. A simplex method for function minimization. Compute J. 1965;7(4):308–13.

14. Boily M-C, Baggaley RF, Wang L, Mâsse B, White RG, Hayes RJ, et al. Heterosexual risk of HIV-1 infection per sexual act: systematic review and meta-analysis of observational studies. Lancet Infect Dis. 2009;9(2):118–29. doi: 10.1016/S1473-3099(09)70021-0.

15. Baggaley RF, Fraser C. Modelling sexual transmission of HIV: testing the assumptions, validating the predictions. Curr Opin HIV AIDS. 2010;5(4):269–76. doi: 10.1097/COH.0b013e32833a51b2.

16. Gray RH, Wawer MJ, Brookmeyer R, Sewankambo NK, Serwadda D, Wabwire-Mangen F, et al. Probability of HIV-1 transmission per coital act in monogamous, heterosexual, HIV-1-discordant couples in Rakai, Uganda. Lancet. 2001;357(9263):1149–53. doi: 10.1016/S0140-6736(00)04331-2.

17. Powers KA, Poole C, Pettifor AE, Cohen MS. Rethinking the heterosexual infectivity of HIV-1: a systematic review and meta-analysis. Lancet Infect Dis. 2008;8(9):553–63. doi: 10.1016/S1473-3099(08)70156-7.

18. Galvin SR, Cohen MS. The role of sexually transmitted diseases in HIV transmission. Nature Reviews Microbiology. 2025;2(1):33–42. doi: 10.1038/nrmicro794.

19. Vittinghoff E, Douglas J, Judson F, McKirnan D, MacQueen K, Buchbinder SP. Per-contact risk of human immunodeficiency virus transmission between male sexual partners. Am J Epidemiol. 1999;150(3):306–11.

20. Hollingsworth TD, Anderson RM, Fraser C. HIV-1 transmission, by stage of infection. J Infect Dis. 2008;198(5):687–93. doi: 10.1086/590501.

21. Weller SC, Davis-Beaty K. Condom effectiveness in reducing heterosexual HIV transmission. Cochrane Database Syst Rev. 2002;(1):CD003255. doi: 10.1002/14651858.CD003255.

22. Auvert B, Taljaard D, Lagarde E, Sobngwi-Tambekou J, Sitta R, Puren A. Randomized, controlled intervention trial of male circumcision for reduction of HIV infection risk: the ANRS 1265 Trial. PLoS Med. 2005;2(11):e298. doi: 10.1371/journal.pmed.0020298.

23. Bailey RC, Egesah O, Rosenberg S. Male circumcision for HIV prevention: a prospective study of complications in clinical and traditional settings in Bungoma, Kenya. Bull World Health Organ. 2008;86(9):669–77. doi: 10.2471/blt.08.051482.

24. Gray RH, Kigozi G, Serwadda D, Makumbi F, Watya S, Nalugoda F, et al. Male circumcision for HIV prevention in men in Rakai, Uganda: a randomised trial. Lancet. 2007;369(9562):657–66. doi: 10.1016/S0140-6736(07)60313-4.

25. Cohen MS, Chen YQ, McCauley M, Gamble T, Hosseinipour MC, Kumarasamy N, et al. Prevention of HIV-1 infection with early antiretroviral therapy. N Engl J Med. 2011;365(6):493–505. doi: 10.1056/NEJMoa1105243.

26. Attia S, Egger M, Müller M, Zwahlen M, Low N. Sexual transmission of HIV according to viral load and antiretroviral therapy: systematic review and meta-analysis. AIDS. 2009;23(11):1397–404. doi: 10.1097/QAD.0b013e32832b7dca.

27. Bavinton BR, Pinto AN, Phanuphak N, Grinsztejn B, Prestage GP, Zablotska-Manos IB, et al. Viral suppression and HIV transmission in serodiscordant male couples: an international, prospective, observational, cohort study. Lancet HIV. 2018;5(8):e438–e47. doi: 10.1016/S2352-3018(18)30132-2.

28. Rodger AJ, Cambiano V, Bruun T, Vernazza P, Collins S, Degen O, et al. Risk of HIV transmission through condomless sex in serodifferent gay couples with the HIV-positive partner taking suppressive antiretroviral therapy (PARTNER): final results of a multicentre, prospective, observational study. Lancet. 2019;393(10189):2428–38. doi: 10.1016/S0140-6736(19)30418-0.

29. Fonner VA, Dalglish SL, Kennedy CE, Baggaley R, O’Reilly KR, Koechlin FM, et al. Effectiveness and safety of oral HIV pre-exposure prophylaxis (PrEP) for all populations: a systematic review and meta-analysis. AIDS. 2016;30(12):1973–83. doi: 10.1097/QAD.0000000000001145.

30. Baeten JM, Donnell D, Ndase P, Mugo NR, Campbell JD, Wangisi J, et al. Antiretroviral prophylaxis for HIV prevention in heterosexual men and women. N Engl J Med. 2012;367(5):399–410. doi: 10.1056/NEJMoa1108524.

31. Marrazzo JM, Ramjee G, Nair G, Palanee T, Mkhize B, Nakabiito C, et al. Pre-exposure prophylaxis for HIV in women: daily oral tenofovir, oral tenofovir-emtricitabine, or vaginal tenofovir gel in the VOICE Study (MTN 003). 20th Conference on Retroviruses and Opportunistic Infections (CROI 2013); March 3-6; Atlanta, USA 2013.

32. Van Damme L, Corneli A, Ahmed K, Agot K, Lombaard J, Kapiga S, et al. Preexposure prophylaxis for HIV infection among African women. N Engl J Med. 2012;367(5):411–22. doi: 10.1056/NEJMoa1202614.

33. Grant RM, Lama JR, Anderson PL, McMahan V, Liu AY, Vargas L, et al. Preexposure chemoprophylaxis for HIV prevention in men who have sex with men. N Engl J Med. 2010;363(27):2587–99. doi: 10.1056/NEJMoa1011205.

34. Thigpen MC, Kebaabetswe PM, Paxton LA, Smith DK, Rose CE, Segolodi TM, et al. Antiretroviral preexposure prophylaxis for heterosexual HIV transmission in Botswana. N Engl J Med. 2012;367(5):423–34. doi: 10.1056/NEJMoa1110711.

35. Bekker L-G, Das M, Abdool Karim Q, Ahmed K, Batting J, Brumskine W, et al. Twice-yearly lenacapavir or daily F/TAF for HIV prevention in cisgender women. N Engl J Med. 2024. Epub July 24. doi: 10.1056/NEJMoa2407001.

36. Kelley CF, Acevedo-Quiñones M, Agwu AL, Avihingsanon A, Benson P, Blumenthal J, et al. Twice-yearly Lenacapavir for HIV prevention in men and gender-diverse persons. N Engl J Med. 2025;392(13):1261–76. doi: 10.1056/NEJMoa2411858.

37. Degenhardt L, Peacock A, Colledge S, Leung J, Grebely J, Vickerman P, et al. Global prevalence of injecting drug use and sociodemographic characteristics and prevalence of HIV, HBV, and HCV in people who inject drugs: a multistage systematic review. Lancet Glob Health. 2017;5(12):e1192–e207. doi: 10.1016/S2214-109X(17)30375-3.

## References

1. United Nations. World Population Prospects: 2024 revision. United Nations Department of Economic and Social Affairs, Population Division; 2024. Available at: https://population.un.org/wpp/.

## References

Bershteyn A, Klein DJ, Eckhoff PA. Age-dependent partnering and the HIV transmission chain: a microsimulation analysis. J R Soc Interface. 2013 Nov 6;10(88):20130613. doi:10.1098/rsif.2013.0613

Bershteyn A, Klein DJ, Wenger E, Eckhoff PA. Description of the EMOD-HIV Model v0.7 [Internet]. arXiv; 2012 [cited 2023 Mar 23]. Available from: http://arxiv.org/abs/1206.3720

Bershteyn A, Gerardin J, Bridenbecker D, Lorton CW, Bloedow J, Baker RS, Chabot-Couture G, Chen Y, Fischle T, Frey K, Gauld JS, Hu H, Izzo AS, Klein DJ, Lukacevic D, McCarthy KA, Miller JC, Ouedraogo AL, Perkins TA, Steinkraus J, Ten Bosch QA, Ting HF, Titova S, Wagner BG, Welkhoff PA, Wenger EA, Wiswell CN; Institute for Disease Modeling. Implementation and applications of EMOD, an individual-based multi-disease modeling platform. Pathog Dis. 2018 Jul 1;76(5):fty059. doi: 10.1093/femspd/fty059. PMID: 29986020; PMCID: PMC6067119. References

## References

1. Phillips, A.N., et al., Sustaining progress in HIV care in Africa with a transition to enabled self-care: a modelling study. The Lancet Global Health, 2026. 14(7).

2. Phillips, A., et al., Potential impact and cost-effectiveness of long-acting injectable lenacapavir plus cabotegravir as HIV treatment in Africa. Nature Communications, 2025. 16(1): p. 5760.

3. Phillips, A.N., et al., Evaluation of antiretroviral regimen switching options in adults with HIV with sustained viral load non-suppression on dolutegravir, lamivudine, and tenofovir in eastern, central, southern, and western Africa: a modelling study. Lancet HIV, 2025.

## References

Pickles M, Cori A, Probert WJM, Sauter R, Hinch R, et al. (2021) PopART-IBM, a highly efficient stochastic individual-based simulation model of generalised HIV epidemics developed in the context of the HPTN 071 (PopART) trial. PLOS Computational Biology 17(9): e1009301. 10.1371/journal.pcbi.1009301

Pickles M, Gregson S, Moorhouse L, Dadirai T, Dzamatira F, Mandizvidza P, et al. (2023) Strengthening the HIV prevention cascade to maximise epidemiological impact in eastern Zimbabwe: a modelling study. Lancet Glob Health 11(7):e1105–e13. 10.1016/S2214-109X(23)00206-1

Cori A, Pickles M, van Sighem A, Gras L, Bezemer D, at al. (2015) CD4+ cell dynamics in untreated HIV-1 infection: overall rates, and effects of age, viral load, sex and calendar time. AIDS 29(18):2435–46. 10.1097/QAD.0000000000000854.

## References

1. Hallett TB, Mangal TD, Tamuri AU, et al. Estimates of resource use in the public-sector health-care system and the effect of strengthening health-care services in Malawi during 2015-19: a modelling study (Thanzi La Onse). Lancet Global Health. 2024.

2. Mangal TD, et al. Assessing the effect of health system resources on HIV and tuberculosis programmes in Malawi: a modelling study. Lancet Global Health. 2024;12(10):e1638–e1648.

3. Mangal, Tara Danielle, et al. “Modelling health outcomes of a decade of HIV, malaria and tuberculosis initiatives, Malawi.” Bulletin of the World Health Organization 103.5 (2025): 304.

4. Chizimba RM, Malera GT. Counting the Uncatchables! Report of the situation analysis of the magnitude, behavioural patterns, contributing factors, current interventions and impact of sex work in HIV prevention in Malawi. Lilongwe: Family Planning Association of Malawi; 2011.

5. Rollins N, Mahy M, Becquet R, Kuhn L, Creek T, Mofenson L. Estimates of peripartum and postnatal mother-to-child transmission probabilities of HIV for use in Spectrum and other population-based models. Sex Transm Infect. 2012;88(Suppl 2):i44–i51.

6. Todd J, Glynn JR, Marston M, et al. Time from HIV seroconversion to death: a collaborative analysis of eight studies in six low– and middle-income countries before highly active antiretroviral therapy. AIDS. 2007;21(Suppl 6):S55–S63.

7. Ferrand RA, Corbett EL, Wood R, et al. AIDS among older children and adolescents in Southern Africa: projecting the time course and magnitude of the epidemic. AIDS. 2009;23(15):2039–2046.

8. Berman L, Prust ML, Maungena Mononga A, et al. Using modeling and scenario analysis to support evidence-based health workforce strategic planning in Malawi. Human Resources for Health. 2022;20(1):1–14.

9. National Statistical Office (NSO) [Malawi] and ICF. Malawi Demographic and Health Survey 2015-16. Zomba, Malawi, and Rockville, MD: NSO and ICF; 2017.

10. Ministry of Health (Malawi). Malawi Population-based HIV Impact Assessment 2020-2021 (MPHIA 2020-2021): Final Report. Lilongwe, Malawi; 2022.

